# Treatment-associated remodeling of gene expression, splicing, and polyadenylation in tuberculosis

**DOI:** 10.64898/2026.11.26.26368852

**Authors:** Simon Tang, Laura Zaragoza-Infante, Lisa Fournier, Zhi Ming Xu, Mariam Ait Oumelloul, Jerry Hella, Raphaëlle Luisier, Klaus Reither, Sebastien Gagneux, Damien Portevin, Jacques Fellay

## Abstract

The treatment of human tuberculosis (TB) is known to alter host gene expression levels of patients, but changes in co- and post-transcriptional mechanisms like alternative splicing and alternative polyadenylation remain uncharacterised. Using RNA sequencing, we profiled gene expression and RNA processing in peripheral blood mononuclear cells from a cohort of Tanzanian patients with active TB undergoing standard anti-TB treatment. Treatment-associated gene expression changes in these patients were dominated by a large downregulation of specific immune pathways and a previously uncharacterised upregulation of interferon-related pathways. Alternative splicing analysis identified shifts in predicted protein domain usage, while alternative polyadenylation analysis revealed gains or losses of active 3’ untranslated regions. Integrative analysis of these gene regulatory layers revealed a coordinated treatment-associated signature centred on DNA repair and glycolytic pathways. Together, our findings show that gene expression, splicing, and polyadenylation programs contribute distinct yet complementary components of the host recovery response during TB treatment, and highlights the additive value of comprehensive transcriptomic analysis to decipher TB immunobiology.

## Introduction

Human tuberculosis (TB) remains the deadliest infectious disease in the world^1^. It is a complex disease caused by *Mycobacterium tuberculosis* (*Mtb*), which hijacks the host immune response, may lay dormant for years, and may manifest in a spectrum of disease states that vary in severity and transmissibility^2–4^. The recommended treatment for drug-susceptible pulmonary TB consists of a six-month regimen of isoniazid, rifampicin, pyrazinamide, and ethambutol (2HRZE/4HR)^5^. However, this chemotherapy has varying success rates across *Mtb* strains^6,7^, patient age^8,9^, comorbidities^10^, and more^1,11^. To better predict and manage TB disease resolution, it is important to characterise how patients recover upon treatment, as well as the ways that host, pathogen, and environmental factors impact recovery.

One approach to investigate treatment-based effects in TB is to characterise shifts in gene expression (GE) within host immune cells. For example, using bulk transcriptomic technologies on blood, researchers have uncovered alternative recovery pathways in TB patients with diabetes mellitus^12,13^, demonstrated that different pathways are prioritised between early- and late-stage treatment^14,15^, and identified gene signatures that distinguish between successfully and non-successfully treated TB patients^12,16^.

However, GE shifts represent only one layer of gene regulation measurable through bulk transcriptomics. RNA sequencing can also capture reads that span the splice junctions of a gene, enabling the quantification of alternative splicing (AS) events^17^. Analysis of this data has revealed how splicing events impact protein domain usage^18,19^, the biological pathways that are coordinated by splicing shifts^20^, and how infections can modulate host splicing patterns^21^. In addition, the same technology can also capture reads that align to the 3’ untranslated region (3’ UTR) of genes, enabling the detection of alternative polyadenylation (APA) events and the quantification of 3’ UTR isoforms of varying lengths^17^. As 3’ UTRs carry binding sites to regulatory elements like microRNAs (miRNAs) and RNA binding proteins (RBPs), shifts in their length can impact transcript stability^22,23^, cellular localisation^24^, and translation efficacy^22^. While differential splicing and polyadenylation patterns between cases with active TB disease and healthy controls have been reported^25,26^, this has never been studied in the context of anti-TB treatment.

In this study, we longitudinally characterised the transcriptional and post-transcriptional profiles of active TB patients undergoing a standard 2HRZE/4HR treatment regimen, using samples and data from a Tanzanian cohort. We performed short read RNA sequencing on peripheral blood mononuclear cells (PBMCs) collected before and after treatment, and quantified shifts in GE, AS and APA. We analysed each layer independently, before running an integrative analysis. We also developed a Snakemake^27^ pipeline, Trident, that enables users to perform similar analyses (github.com/simon-s-tang/trident).

## Results

### Sample Collection

We studied 19 patients with active TB recruited between June 2018 and September 2020 at the Temeke District Hospital of Dar es Salaam, Tanzania. These patients presented with bacteriologically confirmed active TB (Cepheid GeneXpert), and had matched metadata (details in Methods; Supplementary Table 1). PBMCs were isolated from fresh blood samples at time of diagnosis and five months after treatment initiation for drug-susceptible TB (2HRZE/4HR). Due to limited sample availability, 8 patients did not have paired data (6 with samples after treatment, 2 with samples before treatment). A total of 30 blood samples were thus processed for RNA extraction, sequencing and downstream analysis.

### Differential gene expression analysis identifies broad immunological shifts

Performing paired differential GE analysis, comparing post-treatment with pre-treatment samples, we identified 87 differentially expressed genes (DEGs) (Benjamini-Hochberg adjusted False Discovery Rate (FDR) < 0.05, |log2FC| > 1.5) (Fig 1A), including a larger number of downregulated (n = 77) than upregulated genes (n = 10). Functional annotation of the treatment-associated shifts in expression through Gene Set Enrichment Analysis (GSEA) revealed 642 significantly enriched pathways (FDR < 0.05) across Gene Ontology’s (GO) Biological Process (BP), Molecular Function (MF) and Cellular Component (CC), as well as Reactome and Molecular Signatures Database (MSigDB) Hallmark Collection (Supplementary Table 2).

**Figure 1.**
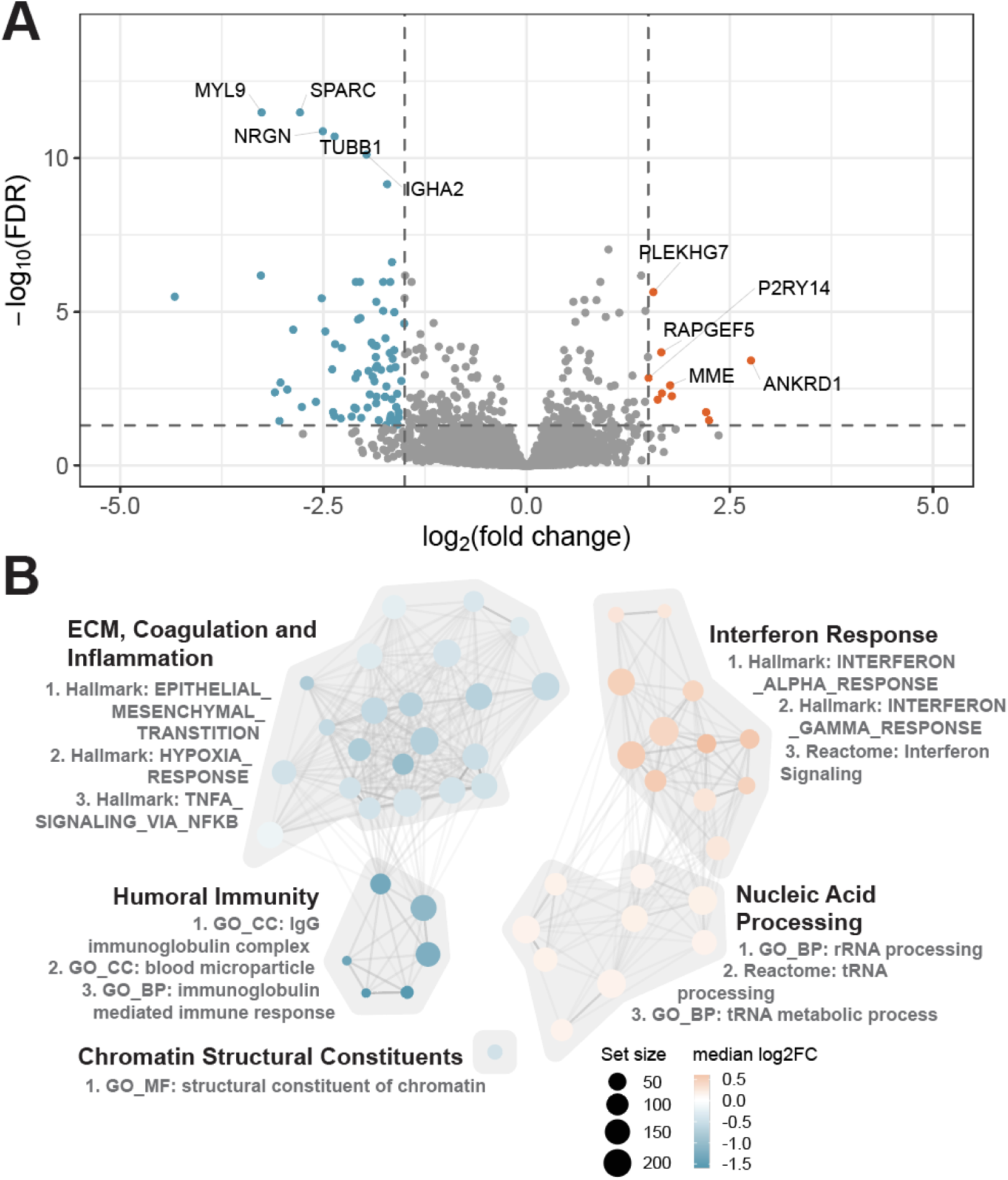
Gene expression changes with anti-TB treatment. A) Volcano plot of paired differential gene expression, after vs before treatment. Dashed lines mark FDR = 0.05 and |log2FC| = 1.5. Orange = upregulated genes, Blue = downregulated genes. The 5 most significant genes in each direction are labelled. B) Gene set enrichment analysis (GSEA) of all tested genes ranked by the DESeq2 v1.46.0 Wald statistic was performed against the three Gene Ontology (GO) categories (Biological Process [BP]; Molecular Function [MF]; Cellular Component [CC]), the Reactome database, and the MSigDB Hallmark collection. The top 10 most significantly enriched pathways from each database were plotted as nodes. Edges were weighted by Jaccard similarity of the sets’ leading-edge genes. Gene sets were then clustered by Walktrap community detection, with each grouped with a grey hull and labelled with a theme name and its three most significant gene sets.

Clustering the top ten enriched pathways from each gene set collection by significance, we identified five clusters of enriched gene sets (Fig 1B). The strongest negatively enriched pathways were associated with the humoral immune response (e.g. GO:0071735 IgG immunoglobulin complex, Normalised Enrichment Score (NES) = −2.37, FDR < 0.01), followed by pathways involved in inflammation (e.g. HALLMARK_TNFA_SIGNALING_VIA_NFKB, NES = −2.25, FDR < 0.01), coagulation (e.g. HALLMARK_COAGULATION, NES = −2.32, FDR < 0.01), extracellular membranes (e.g. HALLMARK_EPITHELIAL_MESENCHYMAL_TRANSITION, NES = −2.36, FDR < 0.01), and chromatin constituents (e.g. GO:0030527 structural constituent of chromatin, NES = −2.42, FDR < 0.01).

Positively enriched pathways were related to DNA maintenance (GO:0140097 catalytic activity, acting on DNA, NES = 1.86, FDR < 0.01), RNA processing (GO:0006364 rRNA processing, NES = 2.04, FDR < 0.01), as well as interferon responses (HALLMARK_INTERFERON_ALPHA_RESPONSE, NES = 3.69, FDR < 0.01; HALLMARK_INTERFERON_GAMMA_RESPONSE, NES = 3.40, FDR < 0.01). To confirm that the positive enrichment of interferon-related pathways was not the result of study-specific gene set collection choice, we validated the direction of the observed interferon shift against two interferon signatures previously shown to be downregulated in whole blood upon anti-TB treatment^14,28^. These two signatures were significantly upregulated in our cohort (Fig S1).

### Alternative splicing analysis identifies modulations in diverse protein domain usage

To identify differentially alternatively spliced events (DASEs), we used rMATS-turbo v4.3.0^29,30^ to perform paired differential splicing analysis. For each splicing event, we calculated the proportion of reads that aligned with an event that included a spliced element or not, measured as Percent Spliced In (PSI; [0-1]), and compared them across treatment time points. This analysis revealed 50 DASEs (FDR < 0.05, |ΔPSI| ≥ 0.1) (Fig 2A). Of these, 17 resulted in the increased inclusion of a spliced segment post-treatment, while 33 resulted in the increased exclusion of a spliced segment. The largest shifts observed were in *CES1* and *RAD17*, which had a splicing event that resulted in a ΔPSI > 0.4 (Fig 2A). Amongst the five types of splicing events captured (skipped exon [SE], alternative 3’ splice site [A3SS], alternative 5’ splice site [A5SS], retained introns [RI] and mutually exclusive exons [MXE]), SE was the most common type of DASE (27/50), while 0 MXE DASEs were identified (Fig 2B). Almost all splicing types captured had more DASEs that favoured the exclusion of a spliced element than a gain. The exception was RI, where more DASEs favoured the inclusion of an intron after treatment (6 retained, 4 lost).

**Figure 2.**
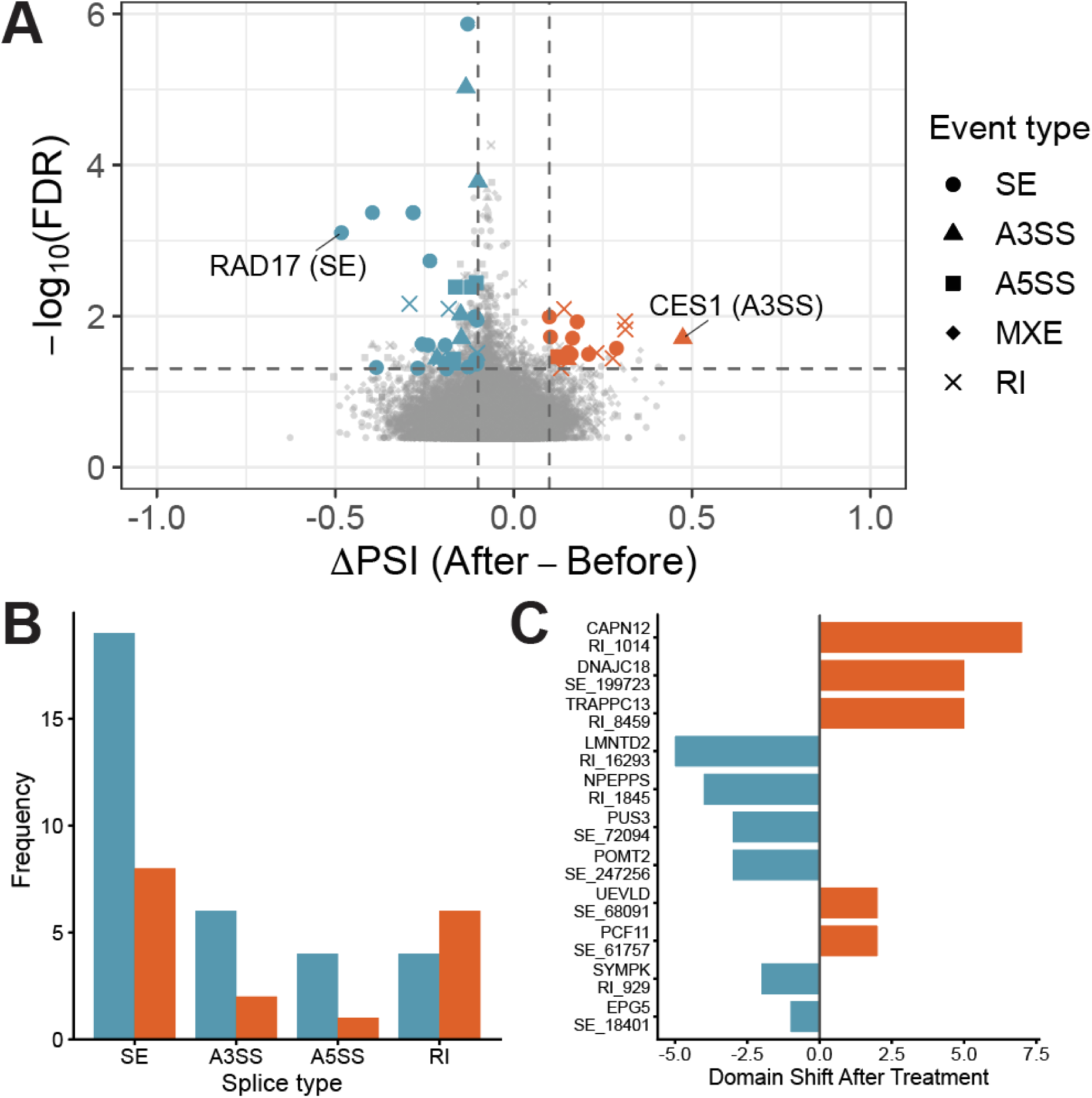
Alternative splicing changes with anti-TB treatment. A) Volcano plot of 216,786 splicing events from rMATS-turbo v4.3.0 after performing paired differential splicing analysis. Dashed lines mark FDR = 0.05 and |ΔPSI| = 0.1. Point shape shows event class (SE, skipped exon; A3SS/A5SS, alternative 3′/5′ splice site; MXE, mutually exclusive exons; RI, retained intron). DASEs with |ΔPSI| > 0.4 are labelled. Orange = a proportional increase of splicing isoforms in a gene that include (INC) a spliced element, Blue = a proportional increase of splicing isoforms in a gene that exclude (EXC) a spliced element. B) Bar plot of the significant splicing events in A), split by INC events (orange) and EXC events (blue). C) SpliceImpactR v0.99.2 domain shift results. The plot shows the number of predicted protein domains gained (orange, right) or lost (blue, left) after treatment for the 11 DASEs whose inclusion and exclusion isoforms differed in at least one domain (Ensembl release 115 protein features). Protein domains were searched across InterPro, Pfam and Gene3D, and the collective sum is shown here.

To identify pathways enriched for these spliced genes, we performed overrepresentation analysis (ORA) on genes that contained at least one DASE. A total of 86 pathways reached nominal significance (p < 0.05), but none survived BH correction (FDR < 0.05) (Fig S2). Some of the most enriched pathways were related to RNA processing (e.g. R-HSA-72187 mRNA 3’-end processing, p = 0.002, FDR = 0.14; GO:0005849 mRNA cleavage factor complex, p = 0.003, FDR = 0.37) and apoptotic pathways (e.g. GO:2001235 positive regulation of apoptotic signalling pathway, p = 0.001, FDR = 0.18).

To understand the impact of these treatment associated shifts at a sequence level, we identified protein domains that were gained or lost due to splicing. Using SpliceImpactR v0.99.2^19^, we predicted protein domain shifts in 11 DASEs (Fig 2C). 5 DASEs resulted in a predicted domain gain, while 6 resulted in a predicted loss. We did not identify any domain families consistently modulated across multiple DASEs (Fig S3).

### Alternative polyadenylation analysis identifies distal-to-proximal 3’ UTR shifts

To understand how 3’ UTR lengths change following anti-TB treatment, we then analysed differential alternative polyadenylation events (DAPAs). For each gene with multiple annotated 3’ UTR isoforms, we used apatools v1.0^24^ to quantify the proportion of reads that aligned to the 3’ ends of the shortest 3’ UTRs (proximal 3’ UTR) against each of the longer 3’ UTR isoforms (distal 3’ UTRs). This was used to calculate a Proximal-to-Distal Ratio (PUD; [0-1]), and a generalised linear mixed model was used to compare PUD ratios across treatment time points.

We identified 7 significant DAPAs across 6 genes (FDR <0.05; ΔPUD >0.1) (Fig 3A). We observed a more distal-to-proximal than proximal-to-distal shift of 3’ UTRs, with 5 genes with shorter 3’ UTRs (*ORAI2, IDO1, ZER1, MICB, NDUFV3*), and 1 with longer 3’ UTRs (*MYO1C*) post-treatment. The lengths of the shifted 3’ UTRs ranged widely, from 363 nucleotides (nt) to 6,669nt. *ORAI2* displayed a dramatic shift from using two distal polyadenylation sites to preferentially using a single proximal polyadenylation site: the resulting 3’ UTR regions were reduced by 6,669 and 2,474nt respectively. To distinguish them, we hereafter denote the longer *ORAI2* DAPA “*ORAI2*_long” and the shorter “*ORAI2*_short”.

**Figure 3.**
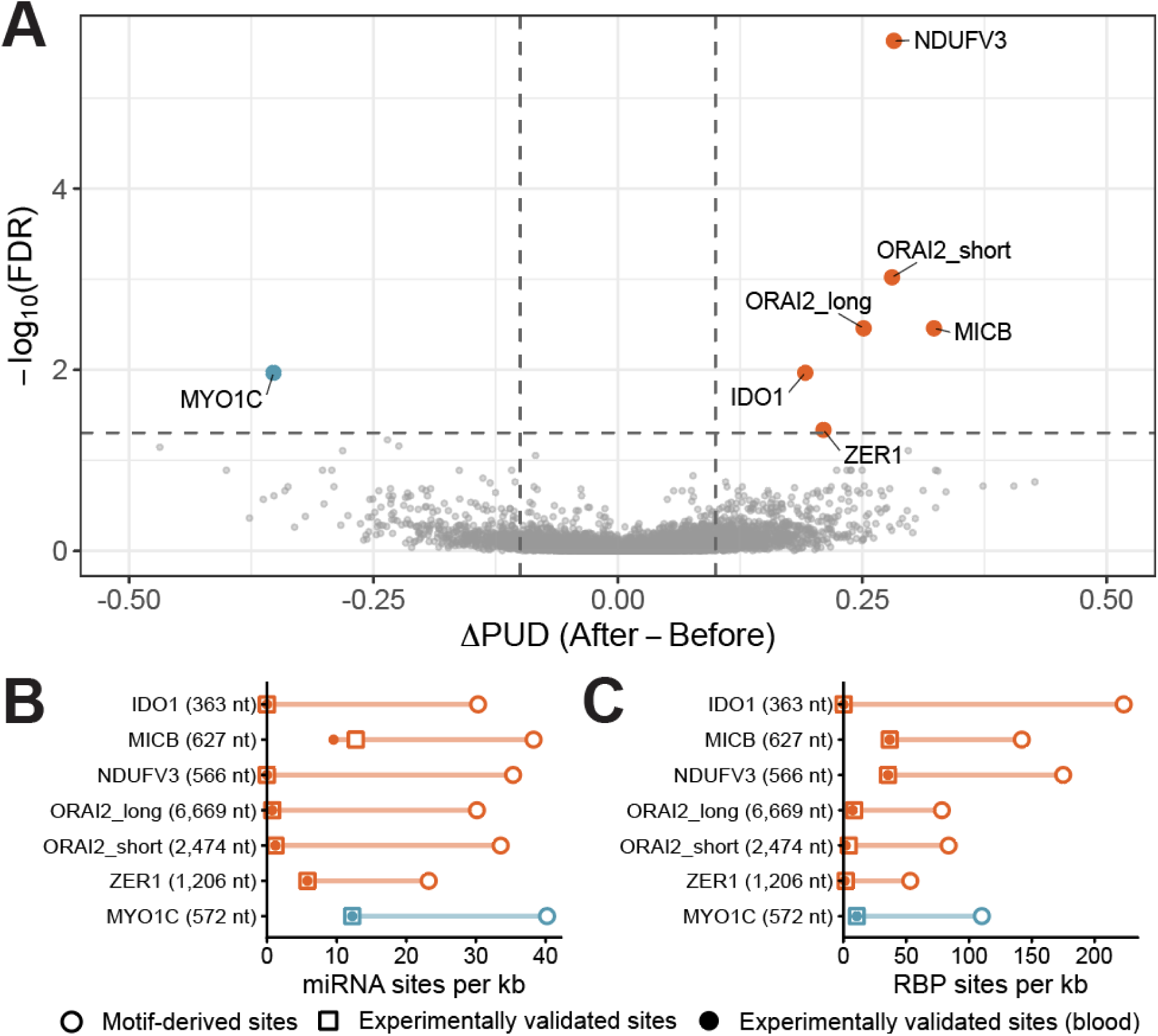
Alternative polyadenylation changes with anti-TB treatment. A) Volcano plot of all 8,424 proximal-distal poly(A) site pairs tested. Dashed lines mark FDR = 0.05 and |ΔPUD| = 0.1. Significant pairs are labelled with their gene name. Orange = proximal-distal poly(A) site pairs that had a distal-to-proximal shift post-treatment, Blue = proximal-distal poly(A) site pairs that had a proximal-to-distal shift post-treatment. As ORAI2 carried 2 DAPAs, they are named here as ORAI2_short and ORAI2_long based on the length of their shifted 3’ UTR segment. B-C) Density of B) miRNA and C) RNA-binding protein (RBP) binding sites in the differential 3’ UTR region of each significant pair, measured as sites/kilobase. This represents sites on the 3’ UTR segment that are either lost (orange) or gained (blue) after treatment. In B), “Motif-derived sites” (open circle) refer to TargetScanHuman (Release 8.0) conserved-family seed matches (8mer, 7mer-m8, 7mer-1a), “Experimentally validated sites” (open square) have DIANA-TarBase v9.0 experimental evidence inside the same 3’ UTR region, and “Experimentally validated sites (blood)” (closed circle) refer to validated miRNA sites targeted by miRNA families expressed in the miR-Blood atlas. In C), “Motif-derived sites” (open circle) refer to transite v1.24.0 motif matches, “Experimentally validated sites” (open square) contain a matching POSTAR2 CLIP peak inside the same 3’ UTR region, and “Experimentally validated sites (blood)” (closed circle) refer to sites targeted by RBPs expressed in PBMCs from our cohort.

To determine if genes that display shifts in 3’ UTR length were enriched in certain pathways, we performed GSEA, ranking tested genes by their most significant DAPAs’ −log10(FDR), signed by their ΔPUD. 185 pathways reached nominal significance (p < 0.05), but none survived BH correction (FDR < 0.05) (Fig S4). Genes that had a distal-to-proximal 3’ UTR shift were nominally enriched in molecular transport (e.g. GO:0005261 monoatomic cation channel activity, NES = 1.80, p = 0.007, FDR = 0.40; GO:1990351 transporter complex, NES = 1.72, p = 0.005, FDR = 0.46) and immune pathways (e.g. HALLMARK_INTERFERON_ALPHA_RESPONSE, NES = 1.59, p = 0.012, FDR = 0.42; GO:0031640, killing of cells of another organism, NES = 1.90, p = 0.001, FDR = 0.48). By contrast, genes with proximal-to-distal 3’ UTR shifts were nominally enriched in translation repression (e.g. GO:0030371 translation repressor activity, NES = −1.95, p = 0.002, FDR = 0.40) and endocytosis pathways (e.g. GO:0006898 receptor-mediated endocytosis, NES = −1.62, p = 0.003, FDR = 0.48).

To understand the potential regulatory activity of the 3’ UTR segments that were gained or lost, we annotated miRNA and RBP sites within these segments. We first annotated putative miRNA sites using TargetScanHuman (Release 8.0)^31^. We identified 307 binding sites across 124 miRNA families. The number of sites per kilobase varied between 23.2-40.2, with *MYO1C* having the highest concentration of sites, and *ZER1* the lowest (Fig 3B). Filtering the miRNA sites for those that were experimentally validated in the DIANA-TarBase v9.0 database^32^ revealed 27 sites. To determine which of these sites were targeted by miRNA families found in blood, we further filtered miRNA families by their presence in the miR-Blood atlas^33^. This resulted in 25 experimentally validated binding sites targeted by 15 blood-expressed miRNA families. Except for *IDO1* and *NDUFV3*, all genes with DAPAs had doubly validated miRNA binding sites. All miRNA sites, as well as their level of evidence, are presented in Supplementary Table 3.

We then annotated putative RBP sites using transite v1.24.0^34^, identifying 918 binding sites across 101 RBPs. The number of sites per kilobase varied between 53.1-223.1, with the *IDO1* 3’ UTR containing the highest density, and *ZER1* the lowest (Fig 3C). Filtering the RBP sites for those that were experimentally validated in the POSTAR2 database^35^ revealed 107 sites. To determine which of these sites were targeted by RBPs found in blood, we filtered RBPs by their expression in our PBMC data. This resulted in 98 sites targeted by 7 blood-expressed RBPs. Again, *IDO1* contained no doubly validated sites. All sites and their level of evidence are presented in Supplementary Table 4.

### Integrated analysis of the three gene regulatory layers reveals complementary and orthogonal shifts

Our single-layer analysis of GE, AS and APA has revealed a number of treatment-associated changes in mRNA expression and structure. To directly compare the three layers, we looked at the intersection of DEGs (FDR < 0.05, |log2FC| ≥ 1.5, n = 87), genes with DASEs (FDR < 0.05, |ΔPSI| ≥ 0.1, n = 42), and genes with DAPAs (FDR <0.05; ΔPUD >0.1, n = 6) (Fig 4A). Only *MZB1* displayed changes across multiple layers, being both significantly downregulated (log2FC = −1.63) and alternatively spliced (A3SS, ΔPSI = +0.15) to favour a 3’ splice site that results in a longer second exon post-treatment (Fig 4B).

**Figure 4.**
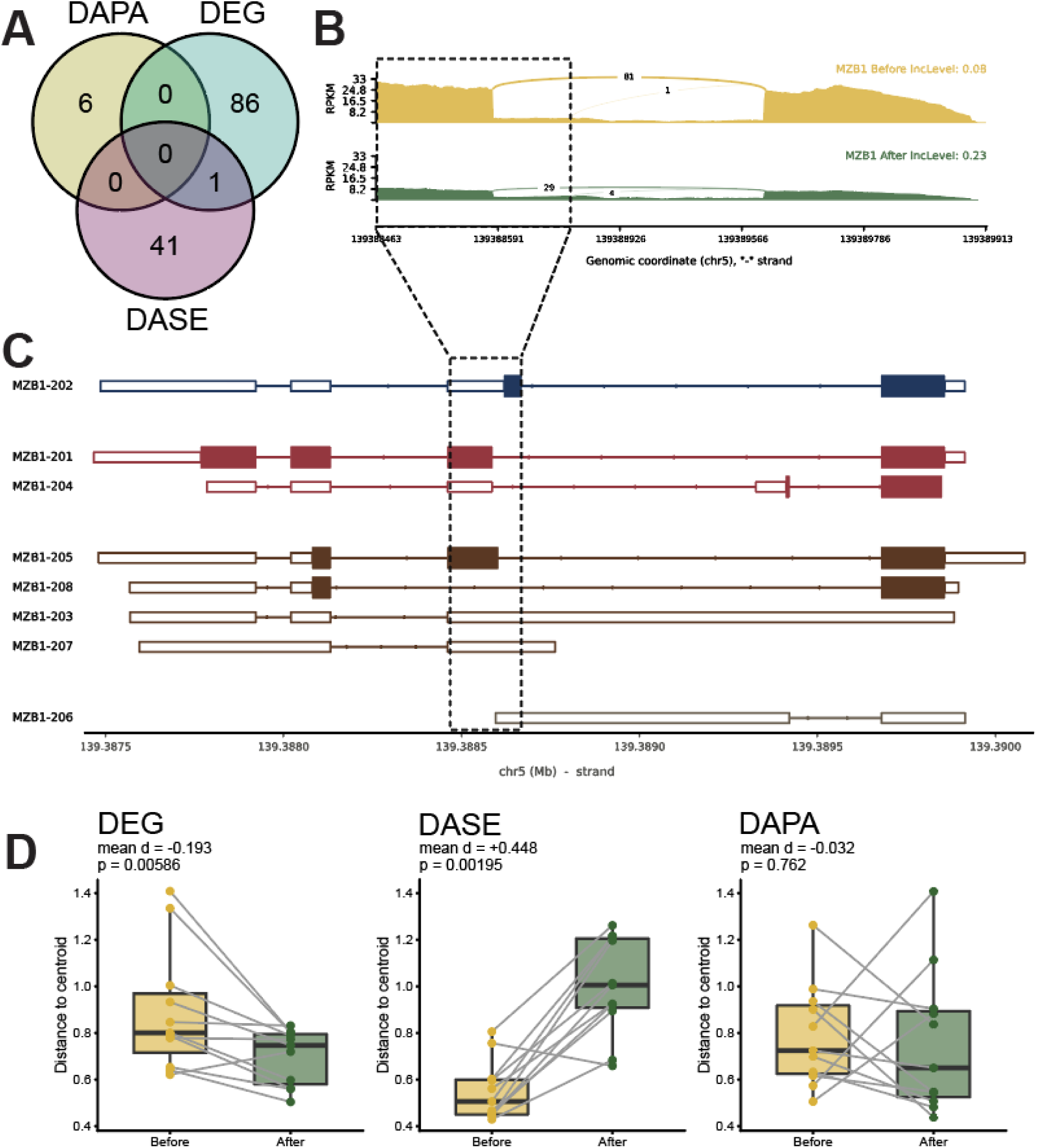
Integrative analysis of significantly shifted events across gene expression, alternative splicing and alternative polyadenylation with anti-TB treatment. A) Venn diagram of genes containing significant events across the three gene regulatory layers. Genes called significant in each layer: DEG = differentially expressed genes (FDR < 0.05, |log2FC| > 1.5), DASE = genes with a differentially alternatively spliced event (FDR < 0.05, |ΔPSI| ≥ 0.1), DAPA = genes with a significant proximal–distal poly(A) site shift (FDR < 0.05, |ΔPUD| > 0.1). B) Sashimi plot of the MZB1 A3SS event (rMATS ID 39165; ΔPSI = +0.149, FDR = 0.037), before (yellow) and after (green) treatment. Read coverage is pooled across samples and are shown in RPKM. Arcs show splice junctions labelled with pooled read counts, and the mean inclusion level of each timepoint is given. C) MZB1 transcripts from Ensembl release 115. Each isoform (MZB1-20X) is colour coded according to its splicing pattern - blue = contains the spliced region from B); red = lacks spliced region according to rMATS junction; brown = lacks the region due to different splice pattern used altogether; grey = transcript does not span entire spliced region. The large dotted box covers the spliced region from B), while in the transcripts themselves, hollow boxes represent untranslated regions, and filled boxes are coding sequences. D) PERMDISP2 analysis applied to z-scored significant events (FDR < 0.05) from variance-stabilised (VST) gene expression (left), z-scored PSI (middle) and z-scored PUD (right) in the 11 patients with paired samples. Box and whisker plots show each sample’s distance to its own timepoint’s centroid, with each patient’s two samples joined. mean d = mean per-patient change in distance to centroid (After − Before; negative = less dispersed after treatment). p = exact paired sign-flip test over all 2^11^ sign patterns.

To further explore the functional impact of *MZB1*’s splice event, we aligned its coordinates with *MZB1* transcripts from Ensembl release 115^36^ (Fig 4C). The splicing event that increased post-treatment aligned with isoform *MZB1-202*, which contains a premature stop codon and is predicted to result in nonsense-mediated decay (NMD) (Fig 4C). The splicing event that decreased post-treatment aligned to the canonical isoform *MZB1-201*, corresponding to the full-length transcript.

Nominally significant pathways enriched in AS and APA suggest a partial overlap with the pathways enriched in the GE analysis (Fig 1B; Fig S2; Fig S4). To explore this, we overlapped the genes with DASEs and DAPAs with the top enriched pathways from Fig 1B. Indeed, we identified 7/42 genes with DASEs that overlapped (*PUS3, RAD17, FAM111A, FANCL, CTSH, CAPN12, LMNTD2*) (Supplementary Table 5). Similarly, we identified 3/6 genes with DAPAs that overlapped (*IDO1, MYO1C, MICB*) (Supplementary Table 6).

To assess how treatment alters patient heterogeneity within the GE, AS, and APA layers, we performed a multivariate dispersion test (PERMDISP2)^37^. Considering only the significantly shifted events (FDR < 0.05), GE patient heterogeneity reduced with treatment (mean shift in distance to centroid [d] = −0.193, p = 0.006), while AS patient heterogeneity increased upon treatment (mean d = +0.448, p = 0.002) (Fig 4D). APA patient heterogeneity on only 7 DAPAs yielded insignificant results (mean d = −0.032, p = 0.76).

### DIABLO integration reveals novel cross-regulation of biological pathways

The previous integrated analysis revealed how significant events within each of the three gene regulatory layers can coordinate responses across treatment. However, we hypothesised that there may be novel features that are not individually discriminatory, but co-vary across layers to coordinate treatment-associated responses. We used DIABLO (Data Integration Analysis for Biomarker discovery using Latent cOmponents)^38^ to search for such features.

We fitted a multilevel DIABLO model to the 11 participants with paired data, which selects features based on intra-individual, treatment-associated changes. We fixed the model at two, multi-modal, latent components and 50 features per layer per component (details in Methods). As the DIABLO’s design parameter (0–1) sets how strongly the model favours agreement between the three transcriptomic layers over each layer’s own separation based on treatment, we compared three design values (0.1, 0.5, 0.9) to find an optimal balance between novel features identified and discriminatory power. At 0.1, which favoured separation based on treatment status but weakly weighted agreement between layers, the selected features of the first component separated all participants by their treatment stage, but had the highest overlap with the single-layer results (21.5% of single-layer genes recovered) (Fig S5). At 0.9, which strongly weighted agreement between layers and weakly weighted separation based on treatment status, few selected features were from the single-layer results (1.3%), but separation was also the weakest: Component 1 separated all 11 patients only on the consensus score, while Component 2 separated 7/11 correctly (Fig S6). At 0.5, only 4.7% of selected features overlapped the single-layer results, yet Component 1 separated all 11 patients and Component 2 separated 10/11 consistently across all three layers (Fig S7). A heatmap of these features further illustrates their separation across timepoints (Fig S8). We therefore used design 0.5 as the final model.

The final DIABLO model captured 300 features spanning 273 genes. To visualise how strongly each feature tracked its own component score, we plotted each component as a correlation network (Fig 5A–B). Several features correlated strongly with their component score, such as a mutually exclusive exon splicing event in *SLC30A6* with Component 1 (r = −0.970) and *PFKFB4* expression with Component 2 (r = −0.974). Among the 10 features most correlated with each component score, Component 1 was dominated by splicing (7/10), while Component 2 was dominated by expression (9/10).

**Figure 5.**
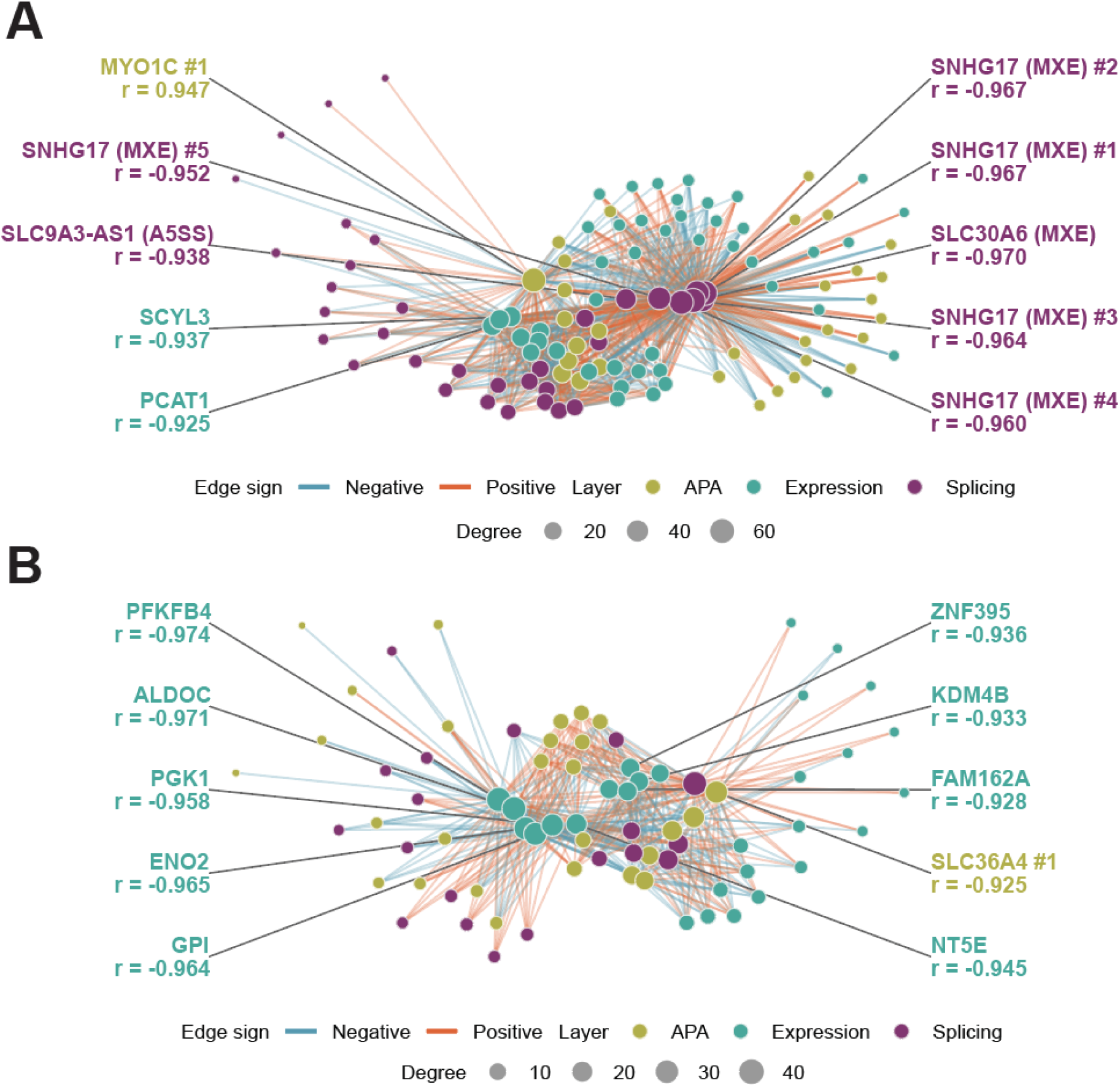
DIABLO integration of gene expression, splicing and polyadenylation layers. A-B) Networks of the features selected on (A) Component 1 and (B) Component 2 of the final DIABLO model. Two features from different layers are connected when the product of their correlations with their own layer’s component score is at least 0.8 in absolute value. Feature nodes increase in size according to the number of its connections to other features (Degree). The ten features most correlated with their own layer’s component score are labelled with their correlation (r) and coloured by their gene regulatory layer. Splicing features are named by gene and event class, and #N numbers multiple features from the same layer and gene.

To functionally annotate the components, we performed ORA on the genes associated with each component, pooled across layers, using the same gene set databases as used before (GO, Reactome and MSigDB Hallmark). Component 1 revealed 22 significantly enriched pathways, all related to DNA repair (e.g. R-HSA-5685942 HDR through Homologous Recombination (HRR), p < 0.001, FDR < 0.01) (Supplementary Table 7). Component 2 revealed 26 significantly enriched pathways related to hypoxia and glycolysis (e.g. HALLMARK_HYPOXIA, p < 0.001, FDR < 0.01; HALLMARK_GLYCOLYSIS, p < 0.001, FDR < 0.01) (Supplementary Table 8). To identify gene regulatory layers that drove this enrichment, we took the union of genes selected across all the significantly enriched pathways of each component and traced them back to the layer from which they were selected. For Component 1, the DNA repair enrichment can be explained by 9 features - 5 splicing, 3 polyadenylation and 1 expression features (Supplementary Table 7). For Component 2, the hypoxia-glycolysis enrichment can be explained by 35 features - 20 expression, 10 polyadenylation and 5 splicing features (Supplementary Table 8).

## Discussion

Investigating the host transcriptomic response during anti-TB treatment provides insights into how patients recover and the immune factors that are implicated in the healing process. Until recently, treatment-based effects had been studied almost exclusively through GE. How post-transcriptional layers shift during treatment, and how they relate to expression changes, was largely unknown. Our work addresses this gap by longitudinally characterising GE, AS and APA shifts in PBMCs from Tanzanian TB patients during treatment.

Our GE analysis largely recapitulated pathways shown to be enriched in whole blood studies. Previous investigations using microarray and short-read sequencing data on whole blood have shown that treatment drives a downregulation in humoral immunity^12,13,15^, extracellular matrix-related genes^39^, and chromatin-related genes^40,41^, consistent with our results and the relaxation of immune and structural pathways (Fig 1B). Similarly, there has been evidence of an upregulation of gene expression related to nucleic acid processing in whole blood^12^. It is known that *Mtb* infections can suppress certain host-mediated pathways to promote bacterial proliferation^42^, so this signal may reflect lymphocyte recovery and a relaxation of TB-driven immunoregulation. The only notable difference we observed with previous results relates to interferon responses, which we found to be increased after successful treatment (Fig 1B; Fig S1), yet have previously been shown in multiple studies to be decreased in whole blood^14–16,28^. As this downregulation has been shown to be largely driven by both a decrease in the proportion of neutrophils and their expression of interferon-stimulated genes induced by TB eradication^28^, which is not captured in PBMCs, this discrepancy is most likely due to differences in the tissue measured. Additional differences like patient genetic ancestry and *Mtb* strain and lineage may also play a role.

In our AS analysis, we observed 50 DASEs that matched expected splicing behaviours. SEs were the most common type of splice events (27/50; Fig 2B), consistent with mammalian splicing patterns^29,43^. We also observed that RIs were the only splice event in which more DASEs gained than lost a spliced element after treatment (Fig 2B). This fits in reverse the loss of RIs previously reported in *Mtb-*infected macrophages^44^. Functionally, our splicing analysis likely captured an idiosyncratic modulation of distinct genes across diverse pathways. This is evidenced by the fact that no pathway was over-represented in the 42 genes with DASEs (Fig S2) and that there were no consistent protein domains that were modulated across the DASEs (Fig S3).

In our APA analysis, we identified 7 DAPAs. In terms of directionality, we observed a primarily distal-to-proximal shift with treatment (Fig 3A), which reverses the proximal-to-distal shift previously observed in macrophages that are infected with *Mtb*^44,45^. Of the 6 genes with DAPAs, 4 (*IDO1, MICB, NDUFV3, and MYO1C*) have known links with TB. *IDO1* is IFN-gamma-inducible, upregulated with TB, and its inhibition improves bacterial control in non-human primates^46^. *MICB*, an MHC class I-related ligand, carries alleles associated with TB susceptibility^47^. *NDUFV3*, a complex I subunit, is downregulated in *Mtb*-infected murine macrophages during a metabolic reprogramming that favours bacterial growth^48^. *MYO1C*, the only gene with a lengthened 3′UTR, encodes a nuclear myosin that is upregulated in the lungs of *Mtb*-infected mice protected by caloric restriction^49^. The remaining 2 genes have relevant immune roles to TB - *ZER1* has been shown to activate the *NLRP1* inflammasome in airway epithelia^50^, while *ORAI2* knockout impairs antiviral T cell responses^51,52^. This analysis thus suggests that shifts in the 3’ UTR length of both established TB-associated genes and additional immune-related genes may influence the host recovery response during TB treatment. As these genes exhibited variability in the density and types of miRNA and RBP sites present on their shifted 3’ UTRs (Fig 3B-C; Supplementary Table 3-4), they are however unlikely to play a coordinated role in treatment response.

Comparing the genes with significant events across GE, AS, and APA revealed largely orthogonal gene sets (Fig 4A). In other diseases and contexts, this lack of overlap has been shown to be an expected outcome as different gene regulatory layers target different genes^53,54^. Additionally, across these three layers, we observed differences in the way patient heterogeneity shifted with treatment. The mean heterogeneity based on significantly shifted GE profiles was reduced after treatment (Fig 4D, left), consistent with disease generally increasing inter-individual expression heterogeneity^55^. Interestingly, we observed an opposite phenomenon for alternative splicing, which showed increased mean heterogeneity after treatment (Fig 4D, middle). While splicing heterogeneity has been shown to be higher in cancer tissue^56^, little is known in the context of infectious diseases.

Despite this, we observed several examples of functional overlap between GE, AS, and APA. At the gene level, we showed that *MZB1* may be doubly silenced via downregulation and splicing-mediated NMD (Fig 4B-C). At the pathway level, we showed that 7/42 genes with DASEs and 3/6 genes with DAPAs were present in the top pathways enriched in the expression data (Supplementary Table 5-6). With DIABLO integration, we showed that DNA repair, glycolytic and hypoxia pathways are co-regulated by features across all three layers (Fig 5A-B). Taken together, this suggests that while GE, AS, and APA can prioritise different genes and are regulated in different ways, there exists coordinated treatment-associated responses across these layers at the gene and pathway level.

Overall, these findings advance our insights into the host response to anti-TB therapy in three directions. First, host recovery involves multiple regulatory mechanisms beyond transcript abundance: AS and APA shifts targeted largely orthogonal sets of genes relative to differential expression, while converging on complementary biological processes including nucleic acid maintenance and interferon responses. Second, multiple post-transcriptional alterations reversed pathogen-induced shifts documented in *Mtb*-infected cellular models, characterised by a restoration of intron retention events and a general shortening of 3′ UTRs post-treatment. This suggests that effective therapy may reverse infection-mediated RNA processing programs. Third, recovery trajectories exhibit layer-specific divergence. While inter-patient heterogeneity in transcript expression reduced following treatment, splicing variability within treatment-responsive events expanded. The simultaneous analysis of GE, AS, and APA is therefore crucial in characterising host recovery signals and identifying diverse biomarkers of therapeutic efficacy.

Technically, our results also demonstrate how short-read transcriptomic datasets can be mined for three gene regulatory layers, and how this can advance our understanding of disease pathogenesis. Applied to other transcriptomic datasets, this approach could uncover new regulatory mechanisms and prioritise genes for experimental follow-up. It could also supply candidate diagnostic, prognostic and treatment-associated markers, including multi-layer signatures (Fig 5A-B). To support such analyses, we developed Trident, a Snakemake pipeline that quantifies mRNA expression, AS and APA from short-read RNA-seq (github.com/simon-s-tang/trident).

There are several limitations to this study. First, the analysis includes one population group and one tissue type. To extend the generalisability of our findings, such as the increase in splicing heterogeneity post-treatment, a larger, multi-ancestry cohort would be needed. Likewise, sequencing mRNA extracted from PBMCs and whole blood from the same patients would reveal whether some of our findings, such as the positively enriched interferon signal post-treatment, are specific to PBMCs. Second, short-read RNA sequencing is known to quantify splicing and polyadenylation less accurately than long-read or 3’-end sequencing approaches^57^, and many results (e.g. *MZB1’s* splicing mediated NMD) would regardless require experimental validation. Thus, results from the analysis of short-read sequencing should be taken as a preliminary foray to justify additional follow-up experiments. Finally, bulk data cannot separate changes within cell types from changes in cell-type proportions. Follow-up investigations applying single-cell approaches may help decipher the cell types driving the observed shifts.

In conclusion, we show that transcriptional and post-transcriptional layers shift in TB patients during treatment and coordinate diverse functions. By extracting more information from a common data type, we expand our understanding of how gene regulatory layers work together during host recovery, and provide a bioinformatics pipeline for researchers to explore these features in other disease contexts.

## Methods

### Participants and ethics

Study participants were part of a larger prospective cohort of 633 adult (age ≥ 18 years) patients with active TB recruited between June 2018 and September 2020 in the Temeke District hospital of Dar es Salaam, Tanzania. Active TB was determined by positive sputum smear microscopy (Ziehl-Nielsen staining) and/or *Mtb* complex MTBC detected by GeneXpert (R) MTB/RIF. The study was approved by the institutional review board of the Ifakara Health Institute (IHI; reference no. IHI/IRB/AMM/No:03-2018), the National Institute of Medical Research Coordinating Committee of the National Institute of Medical Research (NIMR; reference no. NIMR/HQ/R.8c/Vol.1/533) in Tanzania, and the Ethikkomission Nordwest- und Zentralschweiz (EKNZ; reference no. EKNZ UBE-15/42) in Switzerland. All participants signed informed consent, in accordance with the criteria set by the Declaration of Helsinki, to collect whole blood (at the time of diagnosis and 5 months after treatment initiation) for PBMC isolation, cryopreservation and scientific investigation. On the second visit, all study participants were classified as cured from a clinical perspective. Clinical and epidemiological data were collected at the time of recruitment and 5 months after treatment initiation.

### Sample selection

Study participants from the aforementioned cohort were then selected to be included in this study. Eligibility criteria included: (i) no evidence of other prior *Mtb* infection; (ii) no specific risk factors for TB (HIV co-infection, diabetes mellitus, smoking); and (iii) the *Mtb* strain that originally infected the patient was susceptible to TB-antibiotics and belonged to the most frequent lineage in Tanzania, L3. This resulted in 30 blood samples from 19 study participants (13 samples before treatment; 17 samples after treatment). The clinical and demographic data of these patients can be found in Supplementary Table 1.

### PBMCs isolation, cryopreservation and RNA extraction

PBMCs were isolated by density-gradient centrifugation and cryopreserved in LN2 within 5h of phlebotomy. Before processing, PBMCs were washed twice with complete medium (RPMI/10% FBS/1% Penicillin-Streptomycin), and rested overnight at 37°C, 5% CO2. Then, dead cells and debris were removed utilising the Dead Cell Removal kit (#130-090-101; Miltenyi). Cells were counted, pelleted, resuspended in TRI reagent (#R2050-1; Zymo) and stored at −80°C. After, all TRI-treated samples were thawed together on ice and RNA was extracted with the Direct-zol RNA Microprep kit, following the manufacturer’s instructions (#R2062; Zymo). The extracted RNA was quantified with Qubit high sensitivity kit (Qubit HS).

### Library preparation and sequencing

Poly-A enriched mRNA libraries were prepared with the Illumina Stranded mRNA prep protocol (#20040532; Illumina). In brief, 100ng of RNA from each sample was used (or the maximum amount possible if the extraction yielded less than 100 ng). Then the mRNA was captured, eluted, cleaned-up, fragmented and denatured; the cDNA was synthesised and cleaned-up, and the libraries were created, amplified and cleaned. The quantity of each library was assessed with Qubit HS and the quality and fragment size were assessed with TapeStation D5000 Screen Tape. Libraries were then pooled at equimolar concentrations and sequenced with the Illumina NovaSeq X sequencing platform.

### Gene expression quantification and analysis

RNA-seq reads were aligned to the human reference genome (GRCh38, GENCODE release 49) with STAR v2.7.7a^58^ using a two-pass mode. Adapter trimming was performed using fastp v1.3.6^59^. Gene-level read counts were then quantified using featureCounts v2.0.3^60^ using default parameters. Ensembl gene IDs were mapped to HGNC symbols with Ensembl release 115^36^, and counts of IDs sharing a symbol were summed.

Paired differential GE analysis was performed on all 30 libraries (13 pre-treatment, 17 post-treatment) using DESeq2 v1.46.0^61^, where patient ID was used as the blocking factor (∼ patient + timepoint). Genes with ≥10 reads in ≥25% of libraries at each timepoint were tested (14,579 genes). Gene Set Enrichment Analysis (GSEA) was performed using ClusterProfiler v4.14.6^62^ and ReactomePA v1.50.0^63^ on genes ranked by the DESeq2 Wald statistic. Five collections were tested: Gene Ontology (GO) Biological Process (BP), Molecular Function (MF), Cellular Component (CC), Reactome and MSigDB Hallmark (msigdbr v26.1.1), restricted to gene sets of 10–250 genes. GO results were simplified (Wang semantic similarity > 0.7), and gene sets with Benjamini Hochberg-adjusted p-values (FDR) < 0.05 were recorded.

To generate the enrichment-map network, the top 10 significant gene sets per gene set collection by adjusted p-value were combined. Pairwise similarity was defined by the Jaccard coefficient of leading-edge genes between each gene set, and was computed using enrichplot v1.26.6. Gene sets were grouped by Walktrap community detection using igraph v2.2.2 (4-step random walks) and visualised with ggraph v2.2.2.

### Alternative splicing quantification and analysis

To quantify AS events and statistically test their difference across conditions, we used rMATS-turbo v4.3.0^29,30^ paired mode (--paired-stats). As rMATS-turbo requires the exact same individuals across conditions for paired mode, only 22 of 30 RNA sequencing libraries (11 participants with a matched pre- and post-treatment sample) were used in this analysis. To quantify the splicing events, reads were first aligned to the human reference genome (GRCh38), keeping soft-clipped alignments (--allow-clipping). Five classes of splice events were then defined from the GENCODE release 49 annotation - skipped exon (SE), alternative 3’ splice site (A3SS), alternative 5’ splice site (A5SS), mutually exclusive exon (MXE) and retained intron (RI). For each library, the Percent Spliced In (PSI) of each event, defined by the length-normalised proportion of reads supporting the inclusion and skipping of each event’s alternatively spliced region, was quantified. To identify differentially alternative spliced events (DASEs), a paired statistical test of the PSIs of each event across conditions was performed using PAIRADISE v1.0^64^. To reliably identify DASEs, only reads that exclusively aligned to splice junctions were used (Junction Counts tables). Events that were significantly and sufficiently different across conditions (FDR < 0.05, |ΔPSI| ≥ 0.10), as well as sufficiently covered (> 5 reads), were recorded as DASEs.

To functionally annotate significantly spliced genes, over-representation analysis (ORA) was performed using clusterProfiler v4.14.6 and ReactomePA v1.50.0 against the same five gene set collections (GO:BP/MF/CC, Reactome, and MSigDB Hallmark). To analyse DASEs as genes, events were pooled into a gene-unique set, and the background gene set was defined as the genes with at least one coverage-passing rMATS event (11,068 genes).

To determine the putative protein-domain consequences of these splicing events, SpliceImpactR v0.99.2^19^ was used. Briefly, each DASE was aligned to GENCODE release 49 transcripts that either included (INC) or excluded (EXC) the spliced region. Separately, protein-domain and sequence-feature annotations were retrieved for every transcript from Ensembl BioMart (release 115)^65^, and the exon coordinates that they spanned were recorded. For each INC/EXC pair, domains present in one isoform’s protein and absent from the other were called gained or lost according to the sign of the ΔPSI. Only structured-domain annotations (InterPro, Pfam, Gene3D) were reported - low-complexity, coiled-coil, transmembrane, signal-peptide, disorder and ELM linear-motif features were excluded.

### Alternative polyadenylation quantification and analysis

APA usage was quantified as previously described using apatools v1.0^24^. Briefly, a custom 3’ UTR isoform annotation file was first constructed for read alignment. The terminal 300nt of non-overlapping 3’ UTRs from PolyASite v3.0^66^, Ensembl release 110^67^, and RefSeq Release GCF_000001405.40-RS_2023_10 (11 October 2024) were combined, yielding 48,233 isoform windows across 15,640 genes that served as proxy for each 3’ UTR’s expression. Using this, the 3’ UTR usage of each library was quantified using kallisto v0.51.1^68^. In each library, a 3’ UTR isoform was defined as expressed if its count exceeded the 90th percentile of the background component of a two-component Gaussian mixture model fitted to that library’s isoform expression. Isoforms were retained if they were expressed in ≥ 70% of the libraries at either timepoint (14,988 isoforms). For each gene with ≥ 2 retained isoforms, the most upstream one was defined as proximal and each of the other retained isoforms as distal partners. This gave 8,424 proximal–distal pairs in 4,835 genes. Proximal usage per pair and library was defined as the following, where *I_p_* and *I_d_* are the proximal and distal counts:

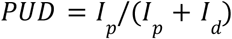

To identify differential polyadenylation usage, each proximal-distal pair was tested with a beta-binomial generalised linear mixed model in glmmTMB v1.1.14^69^ using all 30 libraries. A beta-binomial model allowed for both proportions and coverage to be considered, as well as incorporate the paired design of this study. Each proximal–distal pair was first modelled as cbind(proximal, distal) ∼ timepoint + (1 | patient), with family = “betabinomial”. Proximal and distal referred to each library’s read counts in the proximal and distal 3′ UTR windows, timepoint was pre- versus post-treatment, and (1 | patient) was a random intercept for each patient. To reduce noise when estimating each pair’s dispersion, dispersion was then stabilised by empirical-Bayes shrinkage. Each pair was first fitted independently with free dispersion. Then, a robust loess (family = “symmetric”) trend of log-dispersion against log-mean coverage was fitted. Each pair’s free dispersion estimate was then shrunk towards the trend, weighted by its own standard error. Pairs more overdispersed than the trend by > 2 standard deviations kept their own dispersion estimate, as to not understate their variance.

In the final fits, dispersion was fixed at its shrunken value using glmmTMB’s start and map arguments. The model was then compared by likelihood ratio test with a null model without the treatment term (cbind(proximal, distal) ∼ 1 + (1 | patient)). Events that were significantly and sufficiently different across conditions (FDR < 0.05, |ΔPUD| ≥ 0.10) were recorded as DAPAs.

To functionally annotate genes with significant 3’ UTR shifts, GSEA was performed using the same packages and collections as before (see *Gene expression quantification and analysis*). To collapse DAPAs into genes and pre-rank them for GSEA, all events were ranked by sign(ΔPUD) * −log10(FDR) (the higher the value, the higher proportion of proximal 3’ UTR usage), and each gene was represented by its lowest FDR pair.

Each DAPA pair’s differential region is defined as the 3’ UTR sequence between its proximal and distal poly(A) site. To identify microRNA (miRNA) binding sites on these 3’ UTR segments, TargetScanHuman (Release 8.0)^31^ was used to identify motif-based miRNA sites. Exact seed matching to the 219 conserved human miRNA families’ see sequences was performed, and matches were classed as 8mer, 7mer-m8 or 7mer-A1 so that each site was counted only once. A two-tiered validation approach was then used to validate these sites. miRNA families were first checked to see if they were expressed (median ≥2 RPM) in either B cells, CD4⁺ T cells, CD8⁺ T cells, NK cells or monocytes in the miR-Blood dataset (GEO: GSE225872)^33^. Then, for each 3’ UTR segment, DIANA-TarBase v9.0^32^, a database of experimentally supported miRNA-target interactions and their genomic coordinates, was checked to see if the segment contained an experimentally supported binding site for an miRNA sharing the seed of the motif-identified family.

To identify (RNA binding protein) RBP sites, transite v1.24.0^34^ was first used to score each 3’ UTR segment against its RNAcompete/SELEX-derived motifs. Then, a similar two-tiered validation approach was used to validate these sites. The RBPs predicted to bind to the identified sites were checked to see if they were expressed in the GE results (≥10 raw counts in ≥25% of libraries at each timepoint). Then, for each 3’ UTR segment, POSTAR2^35^, a database of RBP binding sites (peaks) identified by published CLIP-seq experiments, was checked to see if a CLIP peak for the same RBP overlapped the segment.

### PERMDISP2 analysis

To determine if the treatment-associated GE, AS and APA landscape dispersed differently across conditions, PERMDISP2 analysis^37^ was performed using vegan v2.7-3. For each gene regulatory layer, a per-event, z-scored matrix was used to calculate a dissimilarity matrix based on the root-mean-square Euclidean distance. For gene expression, this z-scored matrix was generated from the VST matrix, while AS and PUD’s matrices were generated from the raw PSI and PUD matrices. A PCoA was then calculated to determine each sample’s distance to its condition’s centroid. As this study is paired, significance of dispersion was determined by an exact sign-flip permutation test on per-patient change in centroid distance across conditions (2^11^ = 2,048 within-pair label permutations). This test was run on 1) all events with FDR < 0.05 and 2) all events with non-zero variance.

### DIABLO analysis

To identify features that jointly distinguish pre- and post-treatment samples across GE, AS and APA, DIABLO (Data Integration Analysis for Biomarker discovery using Latent cOmponents)^38^ was performed using block.splsda() in mixOmics v6.30.0^70^. As DIABLO requires the same libraries across all layers and AS was only quantified for the paired libraries, 22 paired libraries from 11 patients were used. The three input matrices were the DESeq2 VST values of the 14,579 tested genes (GE), the PSI values of the 216,786 rMATS events (AS), and the apatools-derived PUD values of the 8,424 tested proximal-distal pairs (APA). As the PSI matrix contained missing values, they were replaced by each event’s mean across libraries. Features with near-zero variance were removed with nearZeroVar(), and the 10,000 most variable features of each block were retained (all 8,424 polyadenylation pairs were kept). As this study was paired, a multilevel approach was used to focus on changes within patients rather than differences between patients^38^. Each block was centred within patients using withinVariation(), and features were scaled to unit variance within block.splsda().

DIABLO was fitted with treatment status as the outcome and on two components. To obtain gene sets large enough for enrichment analysis, the number of features selected per block on each component (keepX) was fixed at 50, giving 150 selected features per component. DIABLO’s design matrix measures how strongly the model favours correlation between blocks over discrimination between treatment status. To choose a value that balances high intra-layer correlation with discriminative ability, models were fitted with design values of 0.1, 0.5 and 0.9 with all other settings fixed. Separation was measured per component as the number of patients shifting in the same direction from their pre-to post- treatment sample on the consensus component. 0.5 was chosen, and all subsequent analysis used this model.

To functionally annotate each component, the genes of all features selected on that component were pooled across the three blocks and tested via ORA with clusterProfiler v4.14.6 and ReactomePA v1.50.0 against the same five gene set collections (GO:BP/MF/CC, Reactome and MSigDB Hallmark). This was tested against the pooled genes that had at least one feature in the DIABLO input (13,003 genes).

To identify associations between features from different layers, a network was built for each component using the similarity score of mixOmics’ circosPlot(). Feature pairs with absolute similarity ≥ 0.8 were connected, and networks laid out with the Fruchterman–Reingold algorithm in igraph v2.2.2.

## Data Availability

All data produced in the present study are available upon reasonable request to the authors.

## Notes

### Competing Interest Statement

The authors have declared no competing interest.

### Author Declarations

Ethics committee/IRB of the Ifakara Health Institute in Tanzania (IHI; reference no: IHI/IRB/AMM/No:03-2018) gave ethical approval for this work. Ethics committee/IRB of the National Institute of Medical Research Coordinating Committee of the National Institute of Medical Research in Tanzania (NIMR; reference no. NIMR/HQ/R.8c/Vol.1/533) gave ethical approval for this work. Ethics committee/IRB of the Ethikkomission Nordwest- und Zentralschweiz (EKNZ) in Switzerland (EKNZ UBE-15/42) gave ethical approval for this work.

### Funding

- Swiss National Science Foundation: 213514

