## Supplementary Figure 1-8 for "Treatment-associated remodeling of gene expression, splicing, and polyadenylation in tuberculosis"

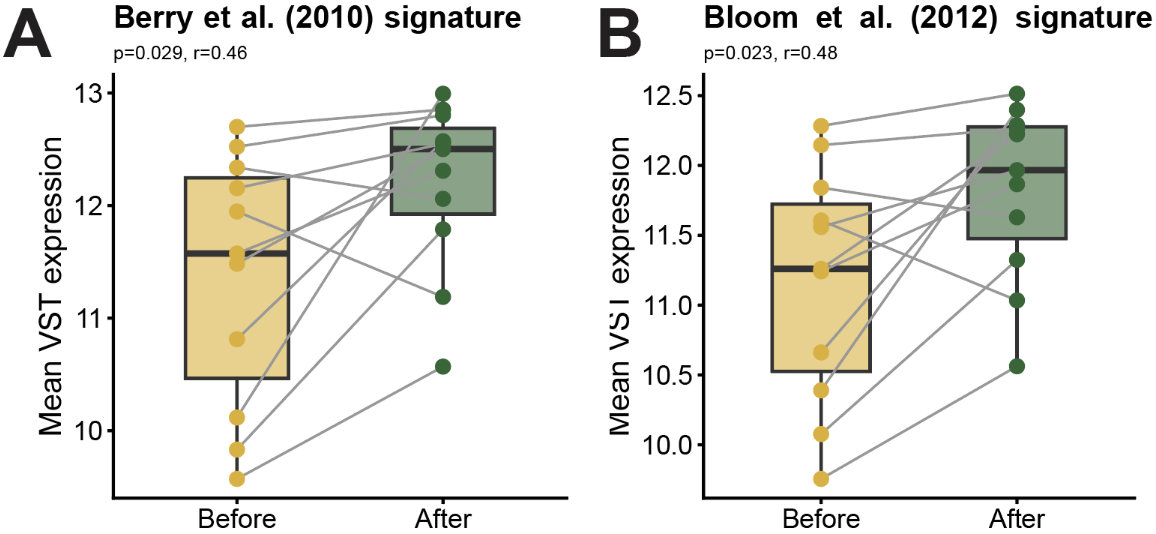



**Supplementary Figure 1. Expression of published interferon signals.** A) the 25 interferon-inducible genes of Berry et al. (2010) and B) the 8 interferon-signalling genes of Bloom et al. (2012). Each point is one patient's mean Variance Stabilising Transformation (VST) expression across the signature genes, shown for the 11 patients sampled at both timepoints; grey lines join each patient's two samples. A two-sided paired Wilcoxon signed-rank test was performed, with the p-value (p) and effect size (r) displayed.

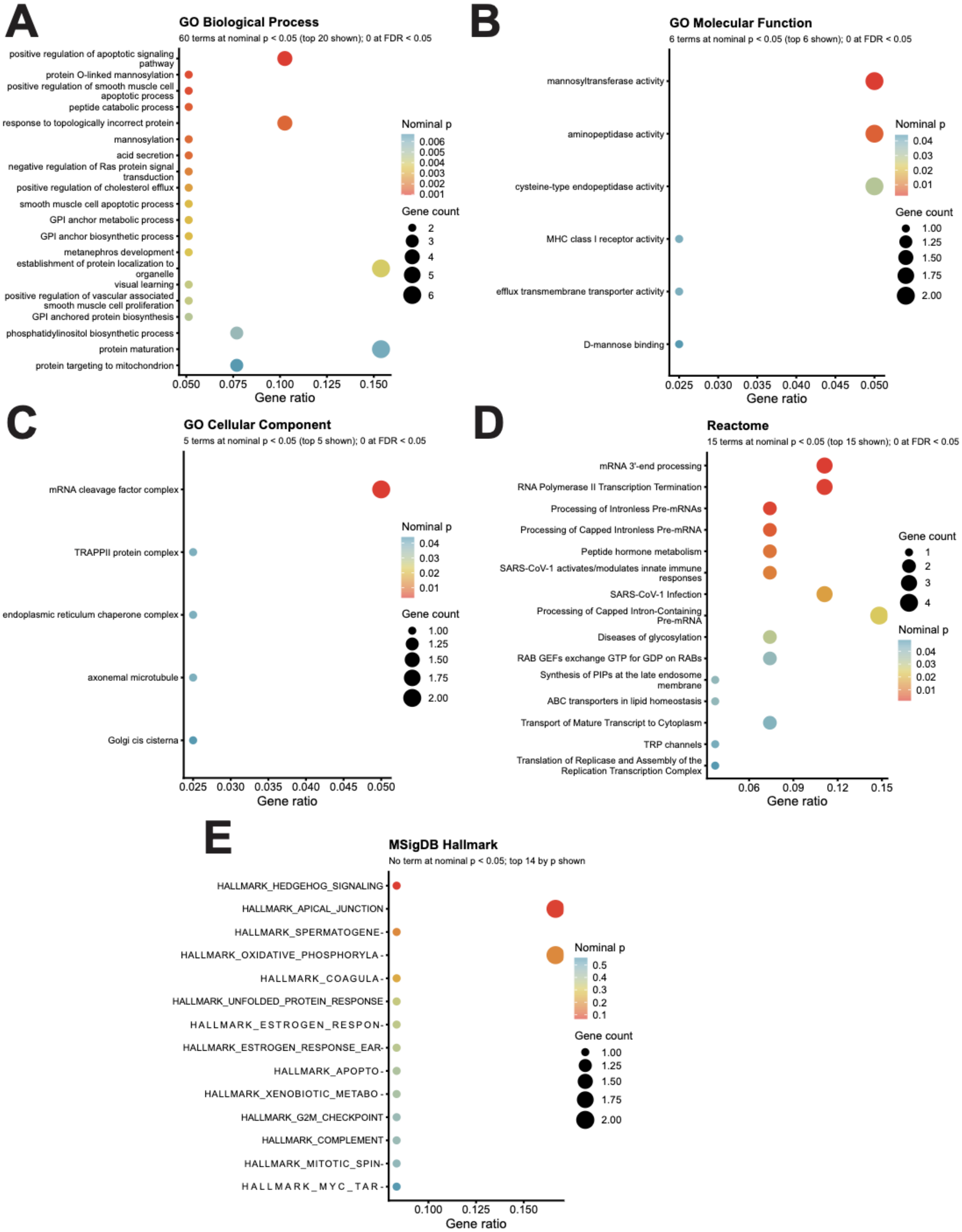

A
GO Biological Process
60 terms at nominal p < 0.05 (top 20 shown); 0 at FDR < 0.05
positive regulation of apoptotic signaling pathway
protein O-linked mannosylation
positive regulation of smooth muscle cell apoptotic process
peptide catabolic process
response to topologically incorrect protein
mannosylation
acid secretion
negative regulation of Ras protein signal transduction
positive regulation of cholesterol efflux
smooth muscle cell apoptotic process
GPI anchor metabolic process
GPI anchor biosynthetic process
metanephros development
establishment of protein localization to organelle
visual learning
positive regulation of vascular associated smooth muscle cell proliferation
GPI anchored protein biosynthesis
phosphatidylinositol biosynthetic process
protein maturation
protein targeting to mitochondrion
0.050 0.075 0.100 0.125 0.150
Gene ratio
Nominal p
0.006
0.005
0.004
0.003
0.002
0.001
Gene count
2
3
4
5
6
B
GO Molecular Function
6 terms at nominal p < 0.05 (top 6 shown); 0 at FDR < 0.05
mannosyltransferase activity
aminopeptidase activity
cysteine-type endopeptidase activity
MHC class I receptor activity
efflux transmembrane transporter activity
D-mannose binding
0.025 0.030 0.035 0.040 0.045 0.050
Gene ratio
Nominal p
0.04
0.03
0.02
0.01
Gene count
1.00
1.25
1.50
1.75
2.00
C
GO Cellular Component
5 terms at nominal p < 0.05 (top 5 shown); 0 at FDR < 0.05
mRNA cleavage factor complex
TRAPPII protein complex
endoplasmic reticulum chaperone complex
axonemal microtubule
Golgi cis cisterna
0.025 0.030 0.035 0.040 0.045 0.050
Gene ratio
Nominal p
0.04
0.03
0.02
0.01
Gene count
1.00
1.25
1.50
1.75
2.00
D
Reactome
15 terms at nominal p < 0.05 (top 15 shown); 0 at FDR < 0.05
mRNA 3'-end processing
RNA Polymerase II Transcription Termination
Processing of Intronless Pre-mRNAs
Processing of Capped Intronless Pre-mRNA
Peptide hormone metabolism
SARS-CoV-1 activates/modulates innate immune responses
SARS-CoV-1 Infection
Processing of Capped Intron-Containing Pre-mRNA
Diseases of glycosylation
RAB GEFs exchange GTP for GDP on RABs
Synthesis of PIPs at the late endosome membrane
ABC transporters in lipid homeostasis
Transport of Mature Transcript to Cytoplasm
TRP channels
Translation of Replicase and Assembly of the Replication Transcription Complex
0.06 0.09 0.12 0.15
Gene ratio
Gene count
1
2
3
4
Nominal p
0.04
0.03
0.02
0.01
E
MSigDB Hallmark
No term at nominal p < 0.05; top 14 by p shown
HALLMARK_HEDGEHOG_SIGNALING
HALLMARK_APICAL_JUNCTION
HALLMARK_SPERMATOGENE-
HALLMARK_OXIDATIVE_PHOSPHORYLA-
HALLMARK_COAGULA-
HALLMARK_UNFOLDED_PROTEIN_RESPONSE
HALLMARK_ESTROGEN_RESPON-
HALLMARK_ESTROGEN_RESPONSE_EAR-
HALLMARK_APOPTO-
HALLMARK_XENOBIOTIC_METABO-
HALLMARK_G2M_CHECKPOINT
HALLMARK_COMPLEMENT
HALLMARK_MITOTIC_SPIN-
HALLMARK_MYC_TAR-
0.100 0.125 0.150
Gene ratio
Nominal p
0.5
0.4
0.3
0.2
0.1
Gene count
1.00
1.25
1.50
1.75
2.00

**Supplementary Figure 2. Pathway over-representation analysis of genes with differential alternative splicing.** Over-representation analysis (ORA) of the 42 genes carrying at least one differentially alternatively spliced event (DASE; FDR $< 0.05$, $|\Delta PSI| \geq 0.1$), against a background of 11,068 genes with at least one splicing event passing the coverage filter. A) GO Biological Process, B) GO Molecular Function, C) GO Cellular Component, D) Reactome, E) MSigDB Hallmark. No term reached FDR $< 0.05$ in any collection, so each panel shows the top terms at nominal $p < 0.05$ (max 20). No Hallmark set reached nominal $p < 0.05$, so E) shows all 14 tested Hallmark sets with at least one gene with a DASE, ranked by p-value.

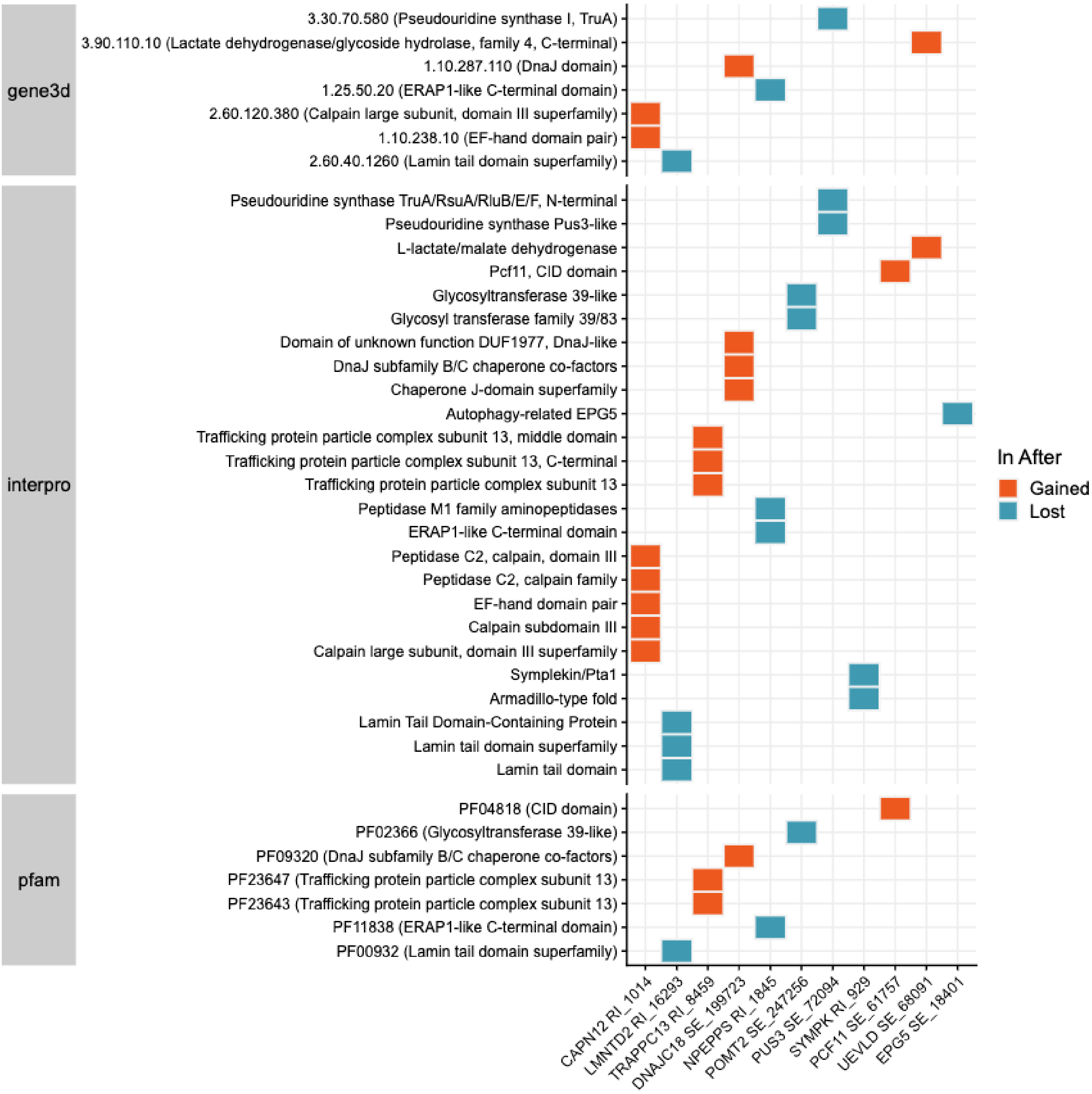


**Supplementary Figure 3. Protein domains changed by differential splicing, predicted with SpliceImpactR.** Of the 50 DASEs, 26 could be matched to an inclusion and an exclusion transcript (GENCODE v49), and 11 of these differed in at least one protein domain annotated in InterPro, Pfam or Gene3D (Ensembl 115 protein features). Each column is one of the 11 DASEs (gene, event type and rMATS ID) and each row a domain present in only one of its two isoforms, grouped by source database (grey boxes, left). Orange, domain gained, and blue, domain lost, in the isoform whose use increases after treatment. Domains shared by both inclusion/exclusion transcripts are not shown.

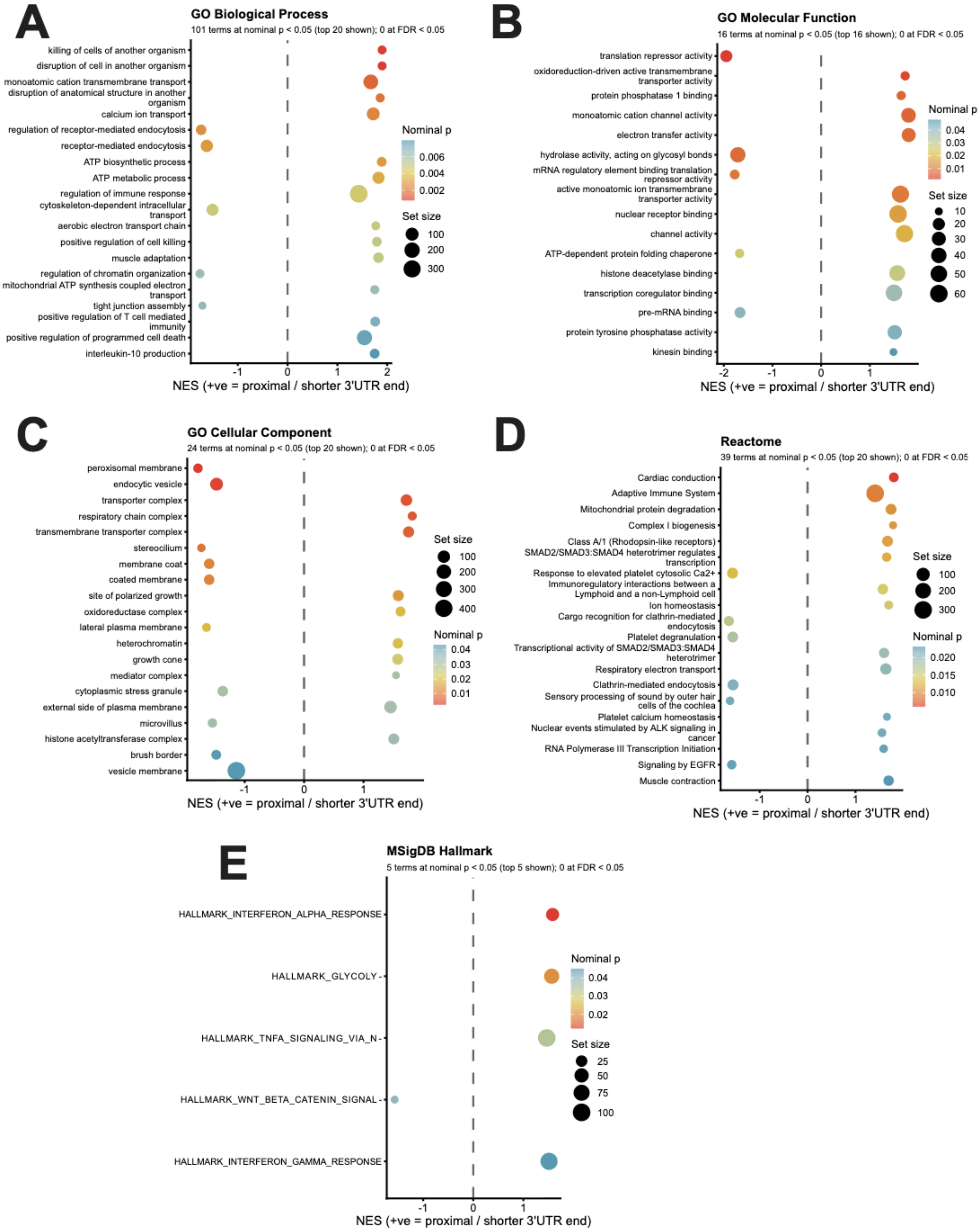

A
GO Biological Process
101 terms at nominal p < 0.05 (top 20 shown); 0 at FDR < 0.05
killing of cells of another organism
disruption of cell in another organism
monoatomic cation transmembrane transport
disruption of anatomical structure in another organism
calcium ion transport
regulation of receptor-mediated endocytosis
receptor-mediated endocytosis
ATP biosynthetic process
ATP metabolic process
regulation of immune response
cytoskeleton-dependent intracellular transport
aerobic electron transport chain
positive regulation of cell killing
muscle adaptation
regulation of chromatin organization
mitochondrial ATP synthesis coupled electron transport
tight junction assembly
positive regulation of T cell mediated immunity
positive regulation of programmed cell death
interleukin-10 production
-1 0 1 2
NES (+ve = proximal / shorter 3'UTR end)
Nominal p
0.006
0.004
0.002
Set size
100
200
300
B
GO Molecular Function
16 terms at nominal p < 0.05 (top 16 shown); 0 at FDR < 0.05
translation repressor activity
oxidoreduction-driven active transmembrane transporter activity
protein phosphatase 1 binding
monoatomic cation channel activity
electron transfer activity
hydrolase activity, acting on glycosyl bonds
mRNA regulatory element binding translation repressor activity
active monoatomic ion transmembrane transporter activity
nuclear receptor binding
channel activity
ATP-dependent protein folding chaperone
histone deacetylase binding
transcription coregulator binding
pre-mRNA binding
protein tyrosine phosphatase activity
kinesin binding
-2 -1 0 1
NES (+ve = proximal / shorter 3'UTR end)
Nominal p
0.04
0.03
0.02
0.01
Set size
10
20
30
40
50
60
C
GO Cellular Component
24 terms at nominal p < 0.05 (top 20 shown); 0 at FDR < 0.05
peroxisomal membrane
endocytic vesicle
transporter complex
respiratory chain complex
transmembrane transporter complex
stereocilium
membrane coat
coated membrane
site of polarized growth
oxidoreductase complex
lateral plasma membrane
heterochromatin
growth cone
mediator complex
cytoplasmic stress granule
external side of plasma membrane
microvillus
histone acetyltransferase complex
brush border
vesicle membrane
-1 0 1
NES (+ve = proximal / shorter 3'UTR end)
Set size
100
200
300
400
Nominal p
0.04
0.03
0.02
0.01
D
Reactome
39 terms at nominal p < 0.05 (top 20 shown); 0 at FDR < 0.05
Cardiac conduction
Adaptive Immune System
Mitochondrial protein degradation
Complex I biogenesis
Class A/1 (Rhodopsin-like receptors)
SMAD2/SMAD3:SMAD4 heterotrimer regulates transcription
Response to elevated platelet cytosolic Ca2+
Immunoregulatory interactions between a Lymphoid and a non-Lymphoid cell
Ion homeostasis
Cargo recognition for clathrin-mediated endocytosis
Platelet degranulation
Transcriptional activity of SMAD2/SMAD3:SMAD4 heterotrimer
Respiratory electron transport
Clathrin-mediated endocytosis
Sensory processing of sound by outer hair cells of the cochlea
Platelet calcium homeostasis
Nuclear events stimulated by ALK signaling in cancer
RNA Polymerase III Transcription Initiation
Signaling by EGFR
Muscle contraction
-1 0 1
NES (+ve = proximal / shorter 3'UTR end)
Set size
100
200
300
Nominal p
0.020
0.015
0.010
E
MSigDB Hallmark
5 terms at nominal p < 0.05 (top 5 shown); 0 at FDR < 0.05
HALLMARK_INTERFERON_ALPHA_RESPONSE
HALLMARK_GLYCOLY
HALLMARK_TNFA_SIGNALING_VIA_N
HALLMARK_WNT_BETA_CATENIN_SIGNAL
HALLMARK_INTERFERON_GAMMA_RESPONSE
-1 0 1
NES (+ve = proximal / shorter 3'UTR end)
Nominal p
0.04
0.03
0.02
Set size
25
50
75
100

**Supplementary Figure 4. Gene set enrichment analysis of alternative polyadenylation changes.** All 4,835 genes with a tested proximal–distal poly(A) site pair were ranked by $\text{sign}(\Delta PUD) \times -\log10(FDR)$, using each gene's lowest-FDR pair. Gene set enrichment analysis (GSEA) was run against A) GO Biological Process, B) GO Molecular Function, C) GO Cellular Component, D) Reactome and E) MSigDB Hallmark. No term reached $FDR < 0.05$, so each panel shows terms at nominal $p < 0.05$ (max 20).

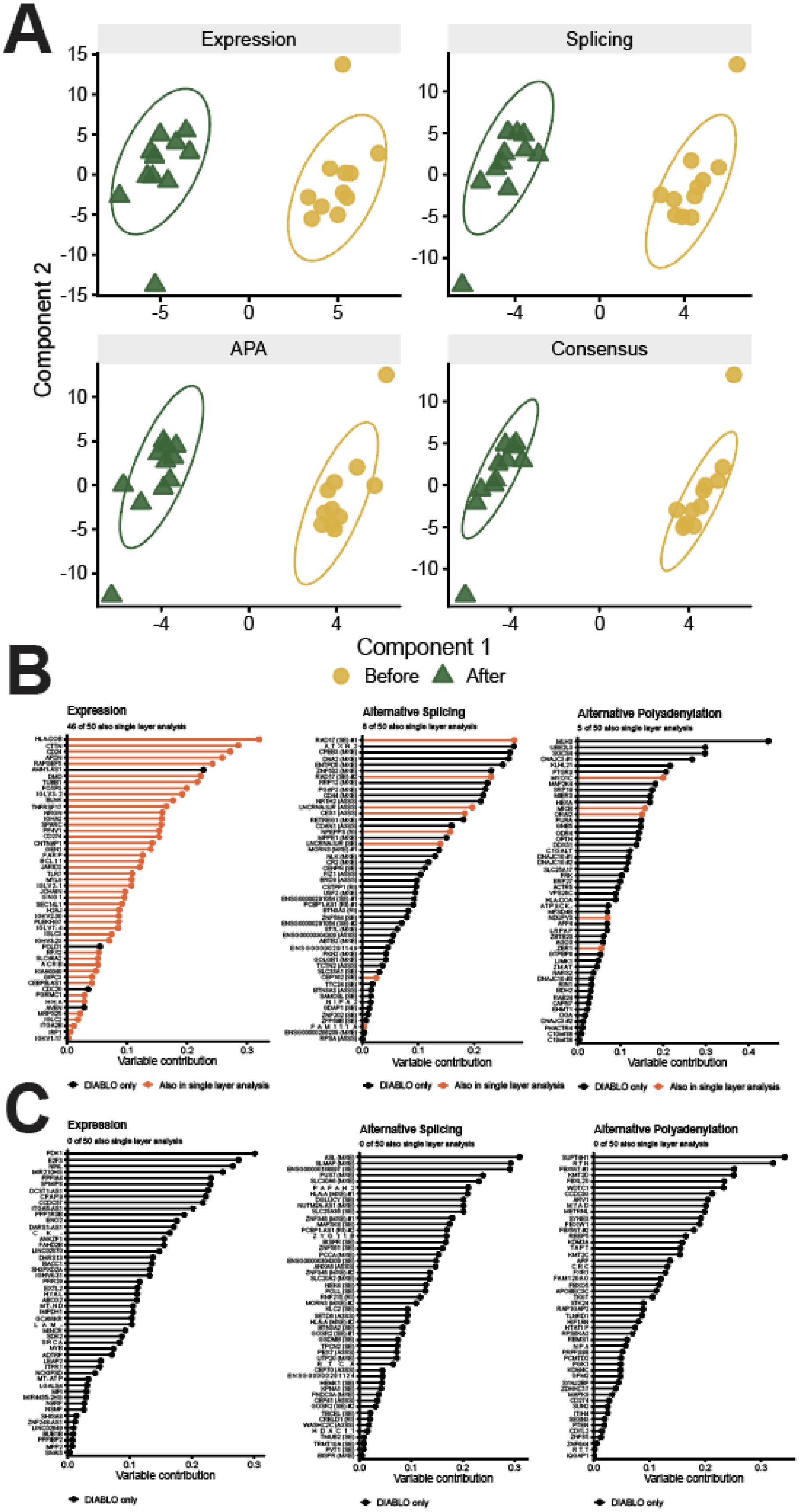

A
Component 2
Expression
15
10
5
0
-5
-10
-15
-5
0
5
Splicing
10
5
0
-5
-10
-4
0
4
APA
10
5
0
-5
-10
-4
0
4
Consensus
10
5
0
-5
-10
-4
0
4
Component 1
Before
After
B
Expression
46 of 50 also single layer analysis
0.0
0.1
0.2
0.3
Variable contribution
DIABLO only
Also in single layer analysis
Alternative Splicing
8 of 50 also single layer analysis
0.0
0.1
0.2
Variable contribution
DIABLO only
Also in single layer analysis
Alternative Polyadenylation
5 of 50 also single layer analysis
0.0
0.1
0.2
0.3
0.4
Variable contribution
DIABLO only
Also in single layer analysis
C
Expression
0 of 50 also single layer analysis
0.0
0.1
0.2
0.3
Variable contribution
DIABLO only
Alternative Splicing
0 of 50 also single layer analysis
0.0
0.1
0.2
0.3
Variable contribution
DIABLO only
Alternative Polyadenylation
0 of 50 also single layer analysis
0.0
0.1
0.2
0.3
Variable contribution
DIABLO only

**Supplementary Figure 5. DIABLO multi-layer integration, design 0.1.** DIABLO (mixOmics block.splsda, multilevel) was fitted to the 22 paired libraries with three blocks: gene expression (VST; the top 10,000 most variable genes), alternative splicing (PSI; the top 10,000 most variable splicing events) and alternative polyadenylation (PUD; all 8,424 proximal–distal pairs). Two components were fitted, with 50 features selected per block per component and a design (between-block association) value of 0.1. A) Each sample's score on Component 1 (x-axis) and Component 2 (y-axis) for each block and for the consensus (mean of the three blocks). Ellipses = 95% t-distribution ellipses per timepoint. B) Features selected on Component 1, ranked by variable contribution (absolute loading) and coloured by their presence in single layer analysis. C) The same for Component 2.

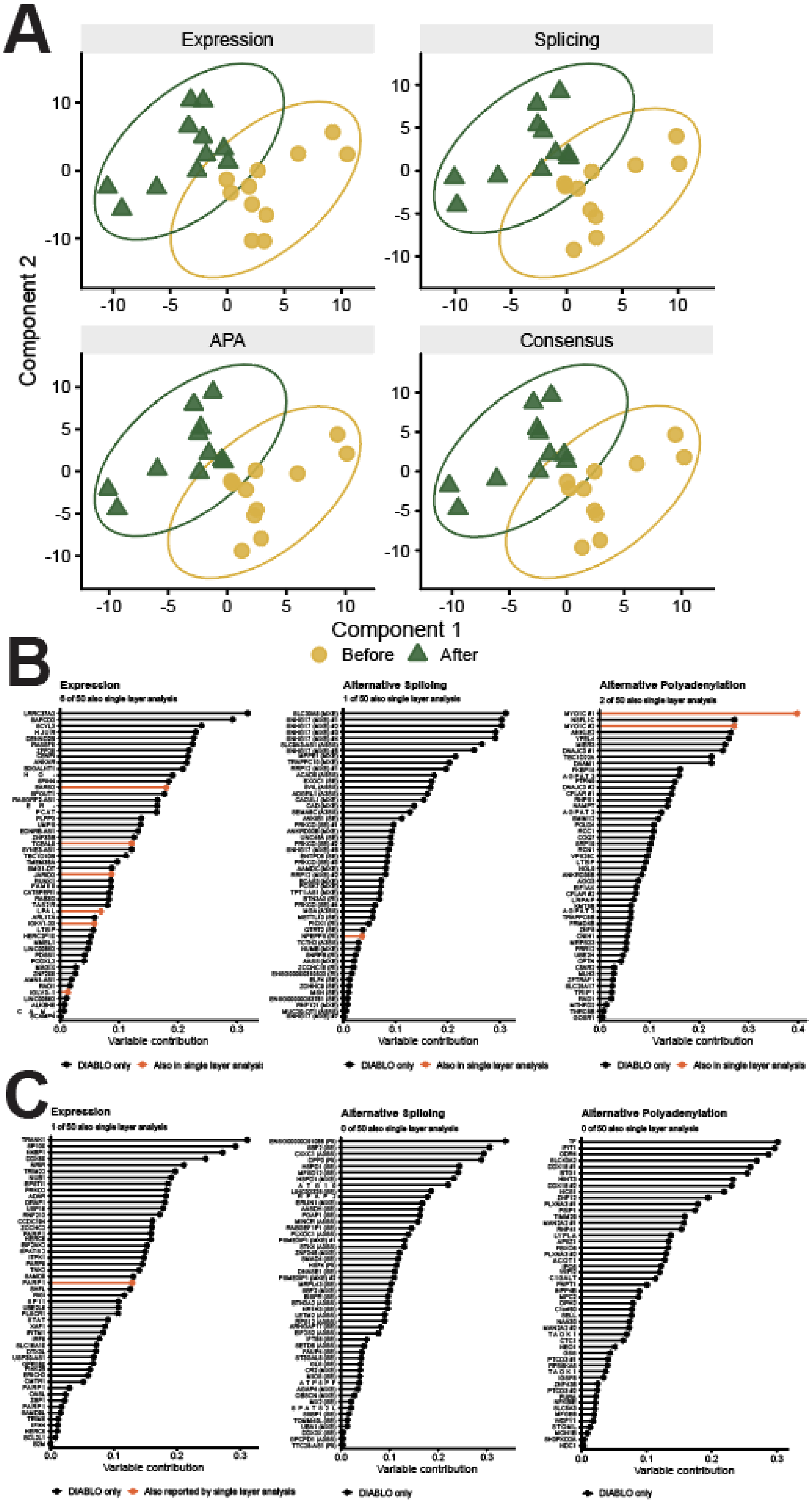

A
Component 2
Expression
10
0
-10
-10 -5 0 5 10
Splicing
10
5
0
-5
-10
-10 -5 0 5 10
APA
10
5
0
-5
-10
-10 -5 0 5 10
Consensus
10
5
0
-5
-10
-10 -5 0 5 10
Component 1
Before
After
B
Expression
6 of 50 also single layer analysis
0.0 0.1 0.2 0.3
Variable contribution
DIABLO only
Also in single layer analysis
Alternative Splicing
1 of 50 also single layer analysis
0.0 0.1 0.2 0.3
Variable contribution
DIABLO only
Also in single layer analysis
Alternative Polyadenylation
2 of 50 also single layer analysis
0.0 0.1 0.2 0.3 0.4
Variable contribution
DIABLO only
Also in single layer analysis
C
Expression
1 of 50 also single layer analysis
0.0 0.1 0.2 0.3
Variable contribution
DIABLO only
Also reported by single layer analysis
Alternative Splicing
0 of 50 also single layer analysis
0.0 0.1 0.2 0.3
Variable contribution
DIABLO only
Alternative Polyadenylation
0 of 50 also single layer analysis
0.0 0.1 0.2 0.3
Variable contribution
DIABLO only

**Supplementary Figure 6. DIABLO multi-layer integration, design 0.9.** DIABLO (mixOmics block.splsda, multilevel) was fitted to the 22 paired libraries with three blocks: gene expression (VST; the top 10,000 most variable genes), alternative splicing (PSI; the top 10,000 most variable splicing events) and alternative polyadenylation (PUD; all 8,424 proximal–distal pairs). Two components were fitted, with 50 features selected per block per component and a design (between-block association) value of 0.9. A) Each sample's score on Component 1 (x-axis) and Component 2 (y-axis) for each block and for the consensus (mean of the three blocks). Ellipses = 95% t-distribution ellipses per timepoint. B) Features selected on Component 1, ranked by variable contribution (absolute loading) and coloured by their presence in single layer analysis. C) The same for Component 2.

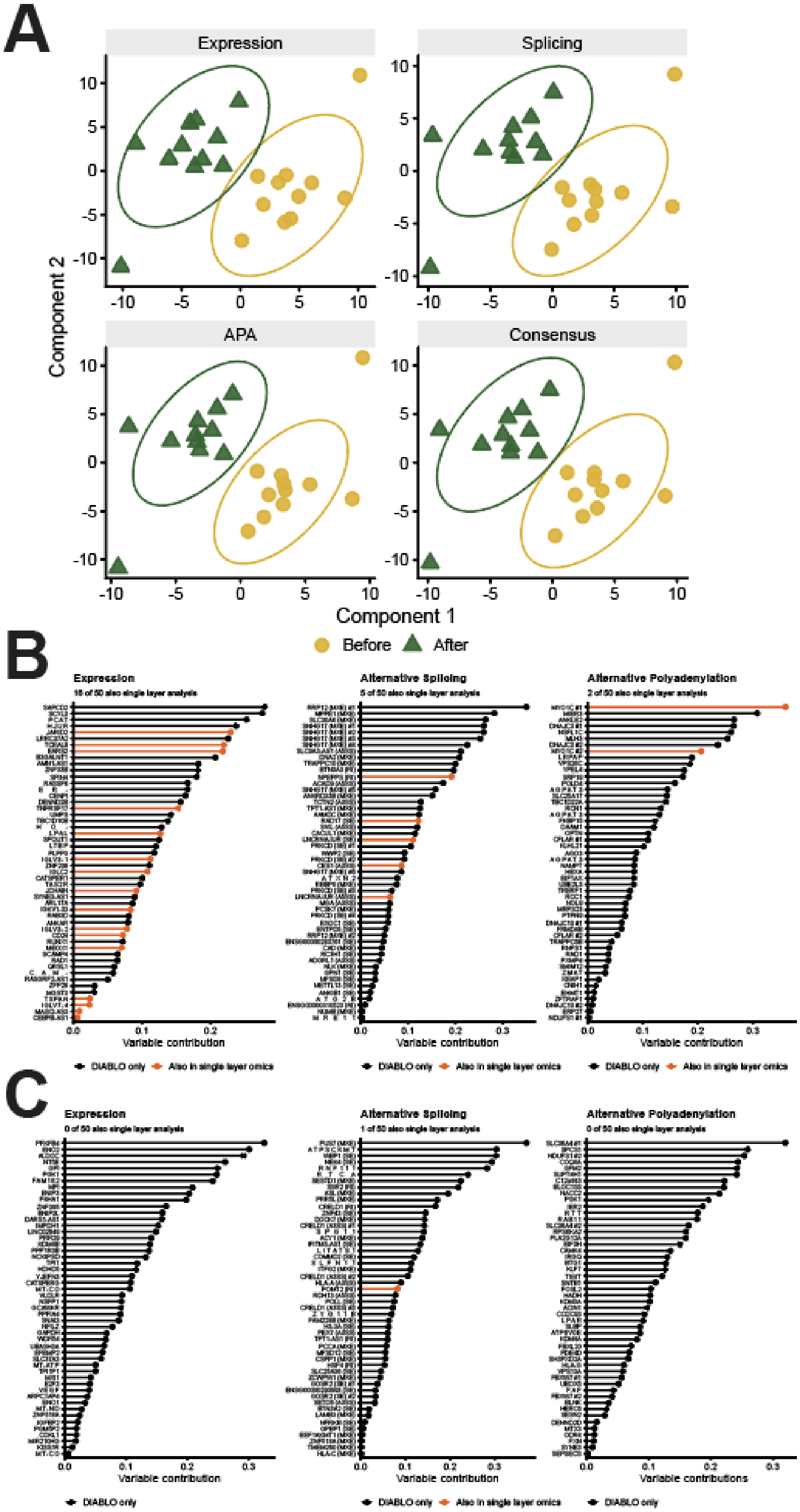

A
Expression
10
5
0
-5
-10
-10 -5 0 5 10
Splicing
10
5
0
-5
-10
-10 -5 0 5 10
APA
10
5
0
-5
-10
-10 -5 0 5 10
Consensus
10
5
0
-5
-10
-10 -5 0 5 10
Component 2
Component 1
Before
After
B
Expression
16 of 50 also single layer analysis
0.0 0.1 0.2
Variable contribution
DIABLO only
Also in single layer omics
Alternative Splicing
5 of 50 also single layer analysis
0.0 0.1 0.2 0.3
Variable contribution
DIABLO only
Also in single layer omics
Alternative Polyadenylation
2 of 50 also single layer analysis
0.0 0.1 0.2 0.3
Variable contribution
DIABLO only
Also in single layer omics
C
Expression
0 of 50 also single layer analysis
0.0 0.1 0.2 0.3
Variable contribution
DIABLO only
Alternative Splicing
1 of 50 also single layer analysis
0.0 0.1 0.2 0.3
Variable contribution
DIABLO only
Also in single layer omics
Alternative Polyadenylation
0 of 50 also single layer analysis
0.0 0.1 0.2 0.3
Variable contributions
DIABLO only

**Supplementary Figure 7. DIABLO multi layer integration, design 0.5.** DIABLO (mixOmics block.splsda, multilevel) was fitted to the 22 paired libraries with three blocks: gene expression (VST; the top 10,000 most variable genes), alternative splicing (PSI; the top 10,000 most variable splicing events) and alternative polyadenylation (PUD; all 8,424 proximal–distal pairs). Two components were fitted, with 50 features selected per block per component and a design (between-block association) value of 0.5. A) Each sample's score on Component 1 (x-axis) and Component 2 (y-axis) for each block and for the consensus (mean of the three blocks). Ellipses = 95% t-distribution ellipses per timepoint. B) Features selected on Component 1, ranked by variable contribution (absolute loading) and coloured by their presence in single layer analysis. C) The same for Component 2.

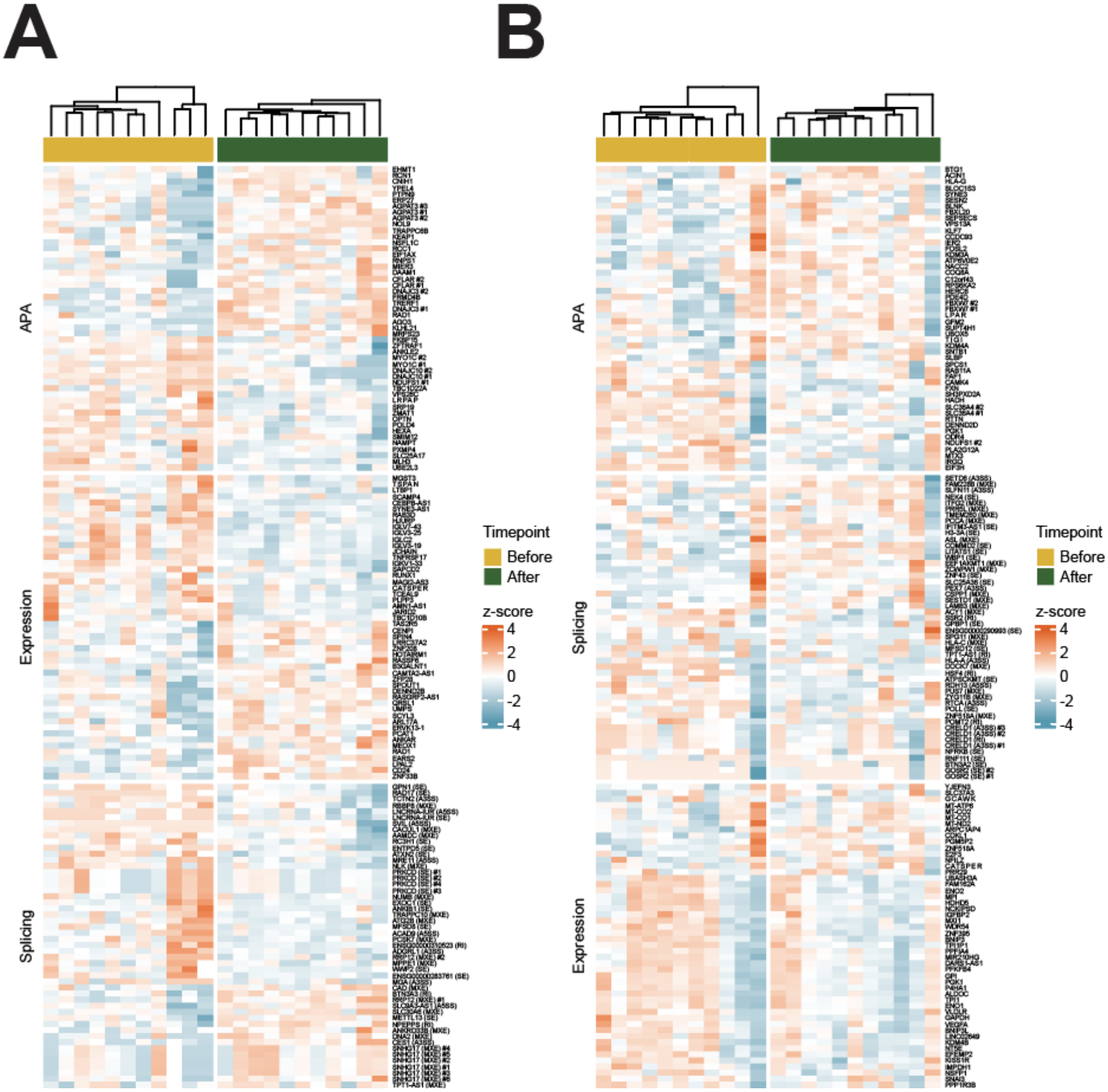


**Supplementary Figure 8. Measured levels of the features selected by DIABLO (design 0.5).** Heatmaps of the 150 features selected on A) Component 1 and B) Component 2 (50 per layer; row blocks by layer). Values are the measured levels (expression = VST, splicing = PSI, APA = PUD) z-scored per row. Columns are the 22 paired libraries, split into Before and After and hierarchically clustered within each timepoint; rows are hierarchically clustered within each layer.
